# When a Tertiary-Center EHR Cannot Support Its Own Protocol: Methodologic Lessons for Making Real-World Data Usable for Causal Inference

**DOI:** 10.64898/2026.12.21.26371123

**Authors:** Aryan Ayati, Shadera Azzam, Vivek A. Rudrapatna

## Abstract

**Background:** Recent years are seeing more studies applying advanced causal inference techniques to electronic health records (EHR) data, given their granularity and proximity to healthcare providers when compared to claims-based data alone. Coupled with doubly-robust, targeted-learning estimators such as targeted maximum-likelihood estimation (TMLE), super-learner nuisance models, and negative-control empirical calibration, EHR data are being explored for regulatory real-world evidence generation as well as more complex epidemiological studies, such as modeling disease-attributable risks. An understated assumption of this growing literature is that these methods are deployable on electronic health record (EHR) cohorts of typical academic-medical-center scale by leveraging the granular clinical data within EHRs that are often missing or incomplete in claims-based data. We tested this assumption.

**Methods:** Under a pre-registered protocol, we attempted to estimate the cumulative-incidence risk difference for a composite of female-specific cancers (breast, ovarian, uterine, cervical) attributable to inflammatory bowel disease (IBD) at a single tertiary center (UCSF Clinical Data Warehouse). We ran the protocol-as-written cohort plus three progressively relaxed sensitivity cohorts (ranging from 143 to 899 matched pairs), with a colon-cancer positive control and a seven-outcome negative-control panel.

**Results:** The primary estimand was statistically inestimable at single-center scale. As the cohort was adjusted under post-hoc sensitivity analyses, the binding constraint shifted — from outcome-event scarcity, to positivity violations, to continuous-covariate degeneracy — and the primary estimator fit only after the covariate panel was data-adaptively reduced. A controlled experiment cleanly separated two constraints: estimator existence (covariate-bound) and estimator power (event-bound). The positive control never recovered the well-established causal relationship between IBD and colorectal cancer with adequate power, and thus empirical calibration was infeasible.

**Conclusions:** Although EHR data contain highly granular data that can help control many systematic biases like confounding and surveillance/detection bias, robust causal inference methods are data hungry and may not be useful with single center data. Nonetheless, we report a reusable methodology — an exposure-leakage covariate audit, feasibility and reconciliation gates, a failure-mode taxonomy, and a two-constraint diagnostic — and an infrastructure roadmap (multi-site federation, registry linkage, claims) that together may make real-world data genuinely usable for causal inference.

## 1. Introduction

Real-world data can inform regulatory and comparative-effectiveness decisions as well as epidemiological studies of disease-attributable risk [1], and the methodologic frontier has moved decisively toward formal causal inference [2]. Doubly-robust and targeted-learning estimators can return consistent effect estimates even when individual nuisance models are misspecified [3], and best-practice guidance increasingly recommends them. What that guidance rarely states is the operating envelope: the range of event rates, covariate dimensions, follow-up lengths, and cohort sizes within which these estimators actually fit and produce interpretable intervals.

Whether a given EHR cohort sits inside that envelope depends on the disease context and the details of the study design; however, it is currently not widespread practice in academic circles to formally and comprehensively check feasibility before an analysis is run. We report a pre-registered attempt in which, for one exposure-outcome pair at a single tertiary center, the study did not — a shortfall that an exploratory power analysis incorporating the full set of inclusion and exclusion criteria would likely have revealed in advance. Our clinical question was whether new-onset IBD alters the risk of female-specific cancers through chronic inflammation, immunosuppression, differential surveillance, and shared susceptibility. The answer to this question is important but is not the contribution of this paper. We deliberately do not report the composite risk difference as a result: doing so would imply a statistical power the cohort does not have. The contribution is a methods study — what a state-of-the-art doubly-robust design demands of its data, how and why it fails at single-center scale, and what it would take to make such data usable.

## 2. The design, in brief

With assistance from Claude Opus 4.8, we designed a single-center, retrospective study to estimate the causal risk difference in female-specific cancers (breast, ovarian, uterine, and cervical as a composite) due to incident inflammatory bowel disease (Figure 1).

**Figure 1.**
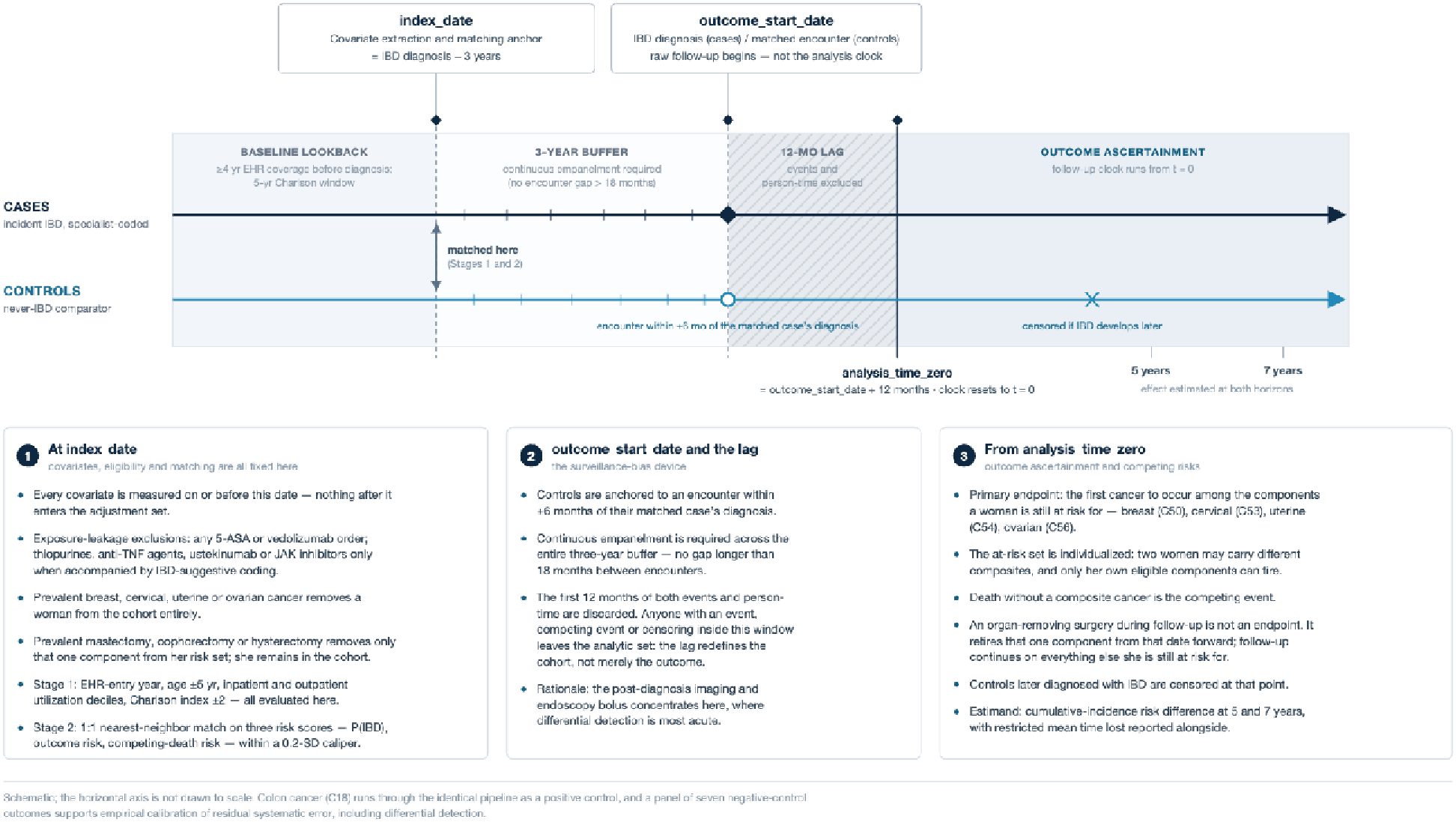
Study design and time-zero alignment: target trial emulation of incident IBD on the risk of female-specific cancers using UCSF electronic health records data.

We publicly pre-registered our protocol on the ISPOR real-world registry on May 21, 2026 [4]. The protocol was designed to be decision-complete: every rule carried a one-line rationale and a machine-checkable assertion the code had to pass. Several design elements are transferable, and we highlight four here.

### An exposure-leakage covariate audit

Every candidate covariate was routed to exactly one disposition — cohort exclusion (a prevalence marker of the exposure, e.g., IBD-specific drugs), per-component risk-set removal (structural ineligibility, e.g., prior hysterectomy), handling by the censoring model (a post-exposure surveillance proxy), or retention as a genuine baseline confounder. This routing is reusable in any EHR study burdened with treatment-proxy covariates.

### Conservative structural-ineligibility defaults

Under coding uncertainty the rule was “remove the affected component, not the woman” — a prevalent hysterectomy makes the uterine and cervical components ineligible, a prevalent mastectomy the breast component. This reduces the eligible cohort size but generalizes to any per-organ composite endpoint.

### A 12-month surveillance-lag redefinition

The post-diagnosis work-up bolus clusters in the first year and drives differential detection, so the protocol excluded both events and person-time in the [diagnosis, +12 months] window and reset the clock, symmetrically across arms. This parallels the wash-out (baseline) window routinely used to restrict analyses to incident cases; applying it to person-time as well as to events keeps the denominator aligned with the numerator.

### A three-leg estimator triangulation (Figure 2)

**Figure 2.**
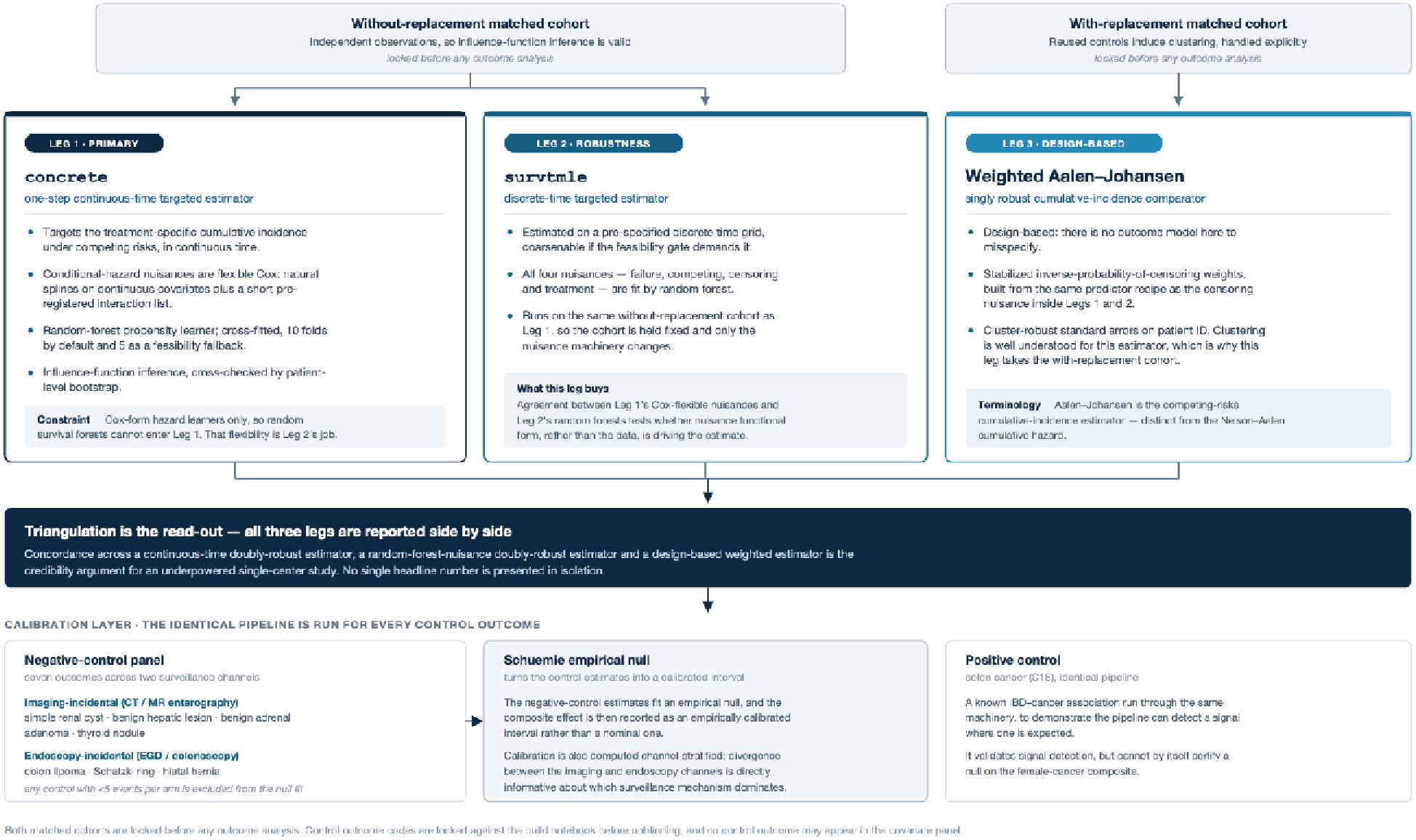
Estimator strategy: three-leg triangulation. All three legs estimate the same quantity, the cumulative incidence of the composite outcome with versus without IBD in the presence of competing risks, and are reported side by side rather than as a single headline number. Leg 1 (primary) is a one-step continuous-time targeted maximum-likelihood estimator (TMLE; R package concrete) fit to the without-replacement matched cohort, in which each control is used once so that observations are independent and influence-function-based confidence intervals are valid. Its nuisance models (the conditional hazards of the outcome, competing events, and censoring, plus the propensity score) are fit with flexible Cox regression and random forests using cross-fitting. Leg 2 (robustness) is a discrete-time TMLE (R package survtmle) on the same cohort, with all four nuisance models fit by random forest; agreement between Legs 1 and 2 indicates that the estimate is not being driven by the functional form of the nuisance models. Leg 3 (design-based) is an Aalen–Johansen estimator, the standard nonparametric estimator of cumulative incidence under competing risks, weighted by stabilized inverse-probability-of-censoring weights and applied to a with-replacement matched cohort; because controls can be reused, standard errors are clustered on patient. Legs 1 and 2 are doubly robust, meaning they remain consistent if either the outcome model or the treatment (propensity) model is correctly specified. Because matching already restricts the analysis to patients with overlapping covariate distributions, these legs rely on nuisance adjustment and targeting rather than inverse-probability-of-treatment weighting, and no externally constructed weight vector is supplied to them. A calibration layer runs the identical pipeline on seven negative-control outcomes and one positive control (colon cancer) to build an empirical null against which the primary estimate can be calibrated [7].

Continuous-time one-step TMLE on a without-replacement matched cohort was the primary leg [5]; discrete-time TMLE with random-forest nuisances provided a functional-form robustness check; and a design-based weighted Aalen–Johansen estimator [6] on a with-replacement cohort supplied cluster-robust comparison (see the data and code availability section for more details). Two further process controls proved their worth precisely because the study failed: a mandatory feasibility gate (a 100-pair pre-flight run before any full pipeline) and a reconciliation gate — a logged code-vs-protocol diff at every build, so that disagreements between design and implementation surface rather than resolve silently. Covariates were selected after constructing a directed acyclic graph representing the causal model [2], which incorporates causes of informative loss to follow-up and potential surveillance bias (Figures 3, 4).

**Figure 3.**
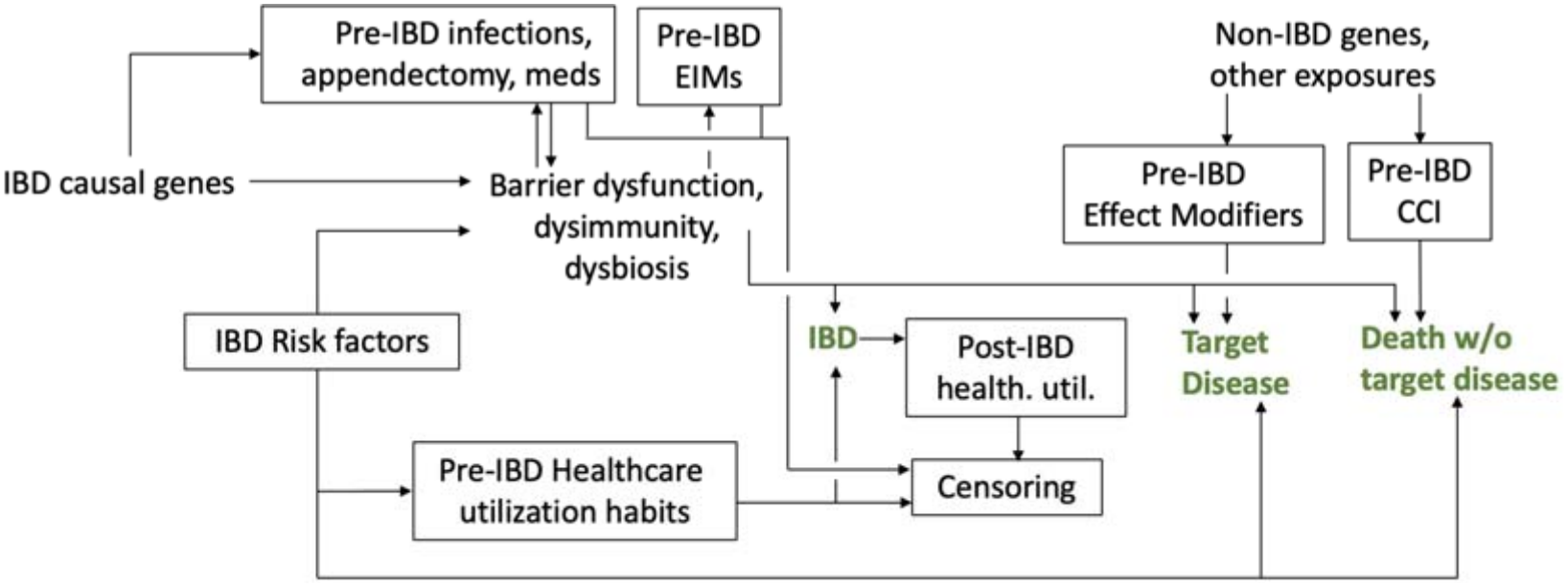
A causal model of the effect of IBD on female-specific cancer incidence under the null hypothesis. The causal model was developed using domain expertise with assistance from Claude Opus 4.8. Boxes indicate variables incorporated into the models to reduce bias. Green bolded variables indicate the exposure, outcome, and competing events.

**Figure 4.**
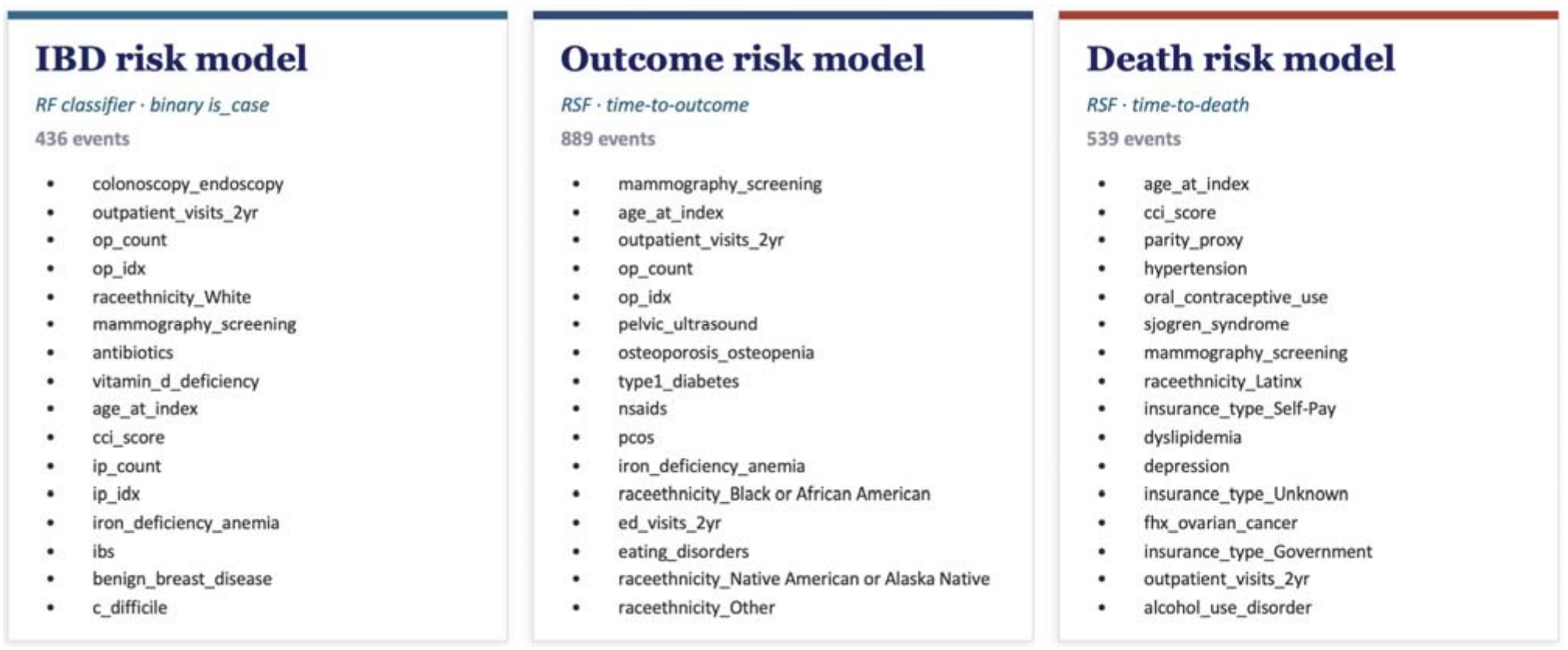
Risk-score model features. Three models were used for matching; we show the top features by importance.

## 3. A structured, reproducible failure

We built the protocol-as-written cohort (143 matched pairs, roughly 10 composite events; Figures 5 and 6) and three progressively relaxed sensitivity cohorts. The eligibility funnel was steep and multiplicative: of 1,204 candidate female IBD cases, continuous-empanelment eligibility alone removed about half of the initially eligible patients, and the full stack of filters left 143 pairs in the final analysis set. Propensity matching worked well — the standardized mean difference on the propensity score fell from 2.18 before matching to 0.016 after [8]. Because the protocol was pre-registered and its feasibility gate passed, the study proceeded as specified. That gate, however, confirmed only that the pipeline could run end to end on a 100-pair pre-flight sample, not that it was adequately powered once every eligibility criterion had been applied.

**Figure 5.**
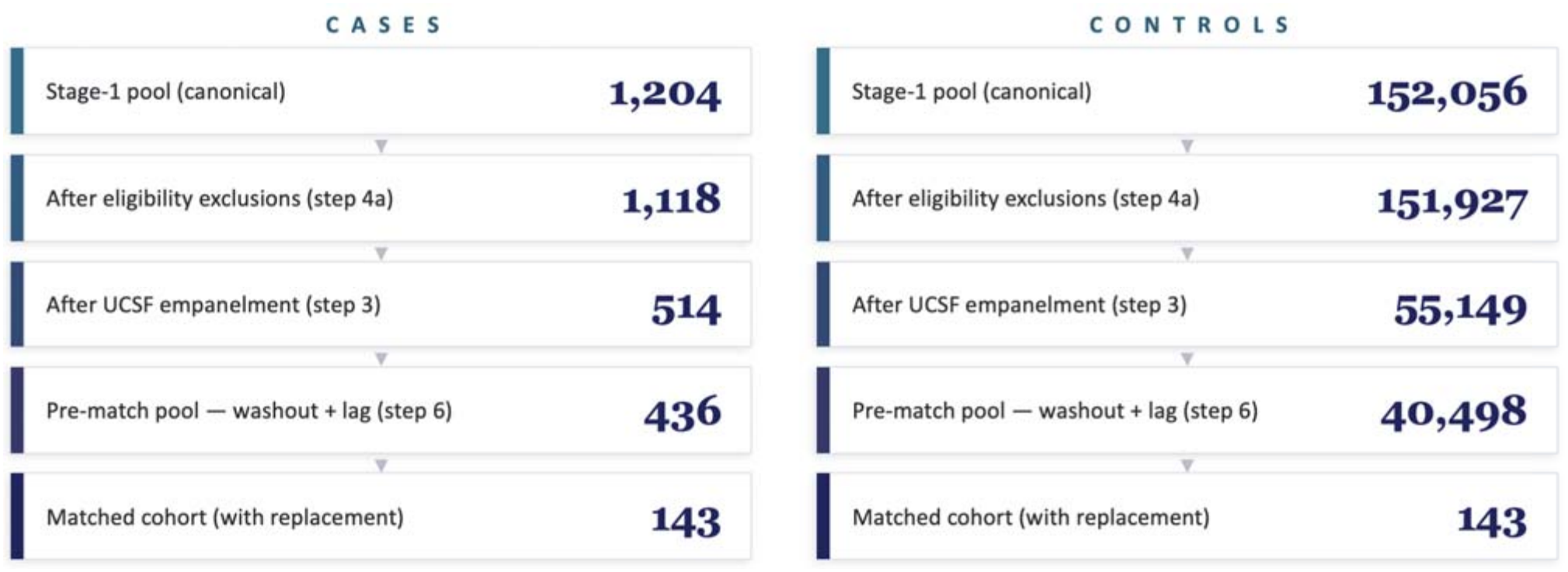
Cohort flow, from stage 1 to the matched cohort. The final cohort of the primary analysis consisted of 143 matched pairs (286 rows). 33% of the eligible cases (436) matched a control patient within the caliper. Step labels (4a, 3, 6) refer to the numbered steps of the pre-registered protocol; steps are displayed in the order in which they were applied in the cohort-building pipeline.

**Figure 6.**
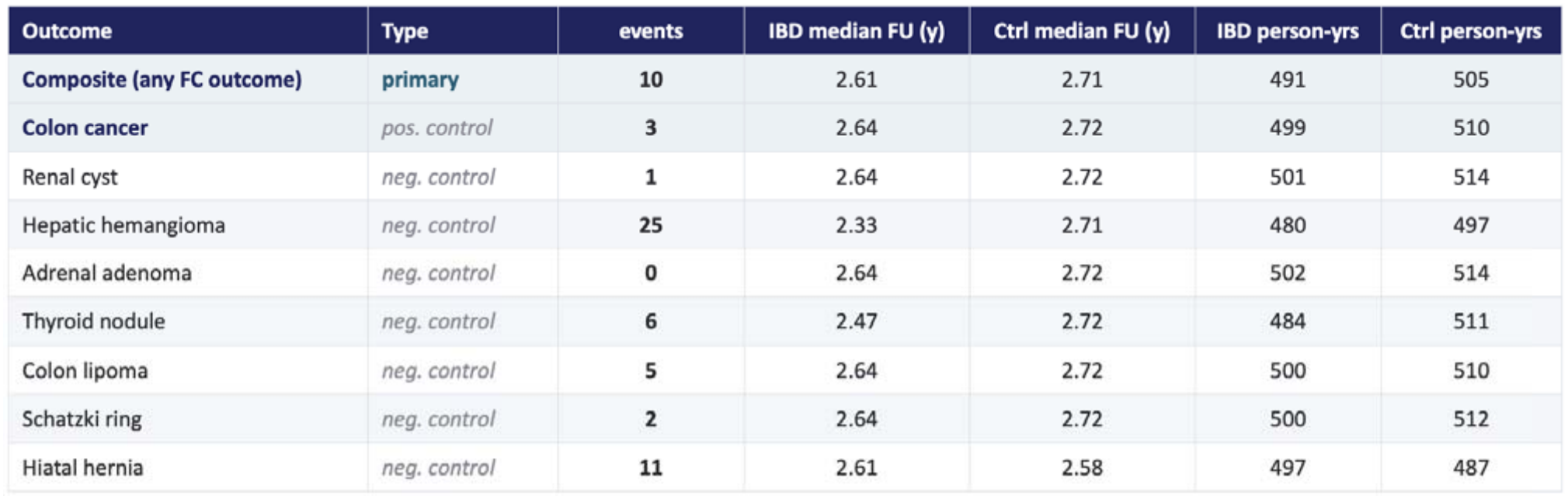
Outcome event summary. Colorectal cancer was the positive control (expected to increase following an IBD diagnosis), whereas the other 7 outcomes were chosen as negative controls (expected to be unchanged following an IBD diagnosis). Negative controls were chosen to capture potential surveillance and detection bias: the effect of greater healthcare utilization in an IBD cohort (e.g. abdominal cross-sectional imaging resulting in incidental diagnoses of hepatic hemangiomas).

The failure was not in the design’s internal logic: the chain linking the causal question to the target-trial specification, eligibility rules, covariate audit, matching, and estimators. Each link behaved as specified, as the balance diagnostics show. Rather, it was at the data-design interface: the point at which the design’s requirements (event counts, covariate dimension, follow-up length, and overlap) meet what a single-center can typically supply.

As the cohort grew, the primary estimator failed three times for three structurally distinct reasons before finally fitting (Table 1). At 143 pairs, every cause-specific cross-validation fold was rank-deficient — roughly 125 parameters against 10 events (event scarcity). At 613 pairs, the propensity super-learner collapsed as rare covariate cells produced quasi-separation (positivity). At 899 pairs, natural-spline knots collapsed onto a point-mass covariate (continuous-covariate degeneracy). Only after the panel was reduced to a data-adaptive core did the estimator converge.

**Table 1.**
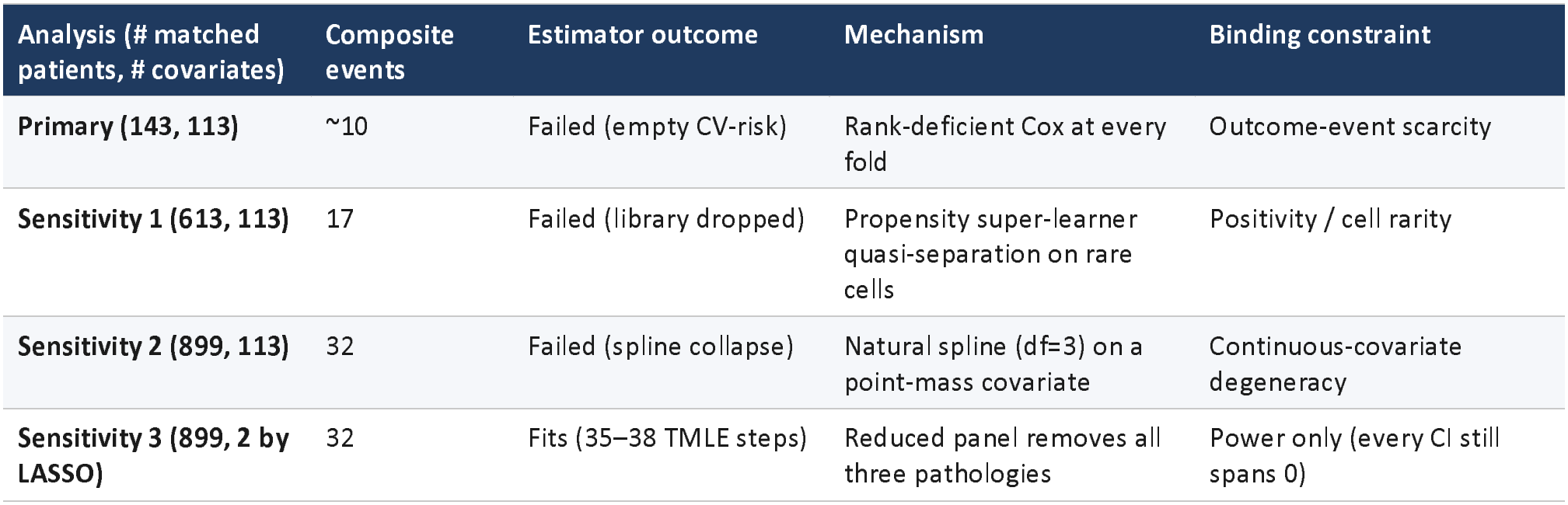
Failure-mode taxonomy across cohort scales (primary estimator).

| **Analysis (# matched patients, # covariates)** | **Composite events** | **Estimator outcome** | **Mechanism** | **Binding constraint** |
|---|---|---|---|---|
| **Primary (143, 113)** | ~10 | Failed (empty CV-risk) | Rank-deficient Cox at every fold | Outcome-event scarcity |
| **Sensitivity 1 (613, 113)** | 17 | Failed (library dropped) | Propensity super-learner quasi-separation on rare cells | Positivity / cell rarity |
| **Sensitivity 2 (899, 113)** | 32 | Failed (spline collapse) | Natural spline (df=3) on a point-mass covariate | Continuous-covariate degeneracy |
| **Sensitivity 3 (899, 2 by LASSO)** | 32 | Fits (35–38 TMLE steps) | Reduced panel removes all three pathologies | Power only (every CI still spans 0) |

A controlled experiment separated two independent constraints. A panel-reduction run changed only the covariate set — same cohort, same 32 events — isolating estimator feasibility (i.e. can any leg fit?) from estimator power (i.e. can it detect anything?). Reducing the panel unblocked existence, yet every confidence interval still spanned zero; resolving a true one-point risk difference would require roughly four times the events. This is, in effect, a post hoc power calculation. An a priori power curve relating the detectable risk difference to the expected number of composite events in the post-eligibility cohort would have exposed this shortfall before any estimator was fit, and we recommend it as a first step for any study adopting this methodology. Fundamentally, the strategy of covariate reduction could not address a deeper problem of event scarcity with our diseases of interest and 10-year dataset. Expanding the cohort 6.3× produced only about 1.7× the cancer events, because relaxed filters preferentially add short-follow-up patients who cannot develop an incident cancer within the window.

Further review of the analytical pipeline revealed a related problem. The colon-cancer positive control — among the most established associations in gastroenterology [9] — was never recovered with adequate power, and none of the seven negative controls were ever estimable, so empirical calibration [7] never ran. A known-positive signal reading as null, and an empirical null that cannot be anchored, are the cleanest possible evidence that this exposure × outcome × design × single-site combination was grossly underpowered, and the effect was inestimable. Had the expected event count under the full eligibility stack been estimated before the cohort was built, the several-fold gap between the events available and the events required would have been visible at the design stage rather than after the fact.

## 4. Why it failed: limitations that generalize

In our view, the problem was not fundamentally with the protocol, but rather the properties of single-center tertiary-care EHR data. Four generalize beyond this study. First, rare exposure, rare outcome, and long required follow-up multiply, so the count of patients-with-event sits in the single-to-low-double digits even after relaxing filters several-fold. Because each requirement multiplies the eligible pool by a fraction rather than subtracting a fixed number, the expected event count is roughly the product of exposure prevalence, outcome incidence, and the share of patients with enough observed follow-up; when all three are small, even a large warehouse yields few informative patients, and relaxing one filter recovers little while the others remain binding. Second, tertiary-referral selection enriches for severe, treatment-refractory disease, narrowing the case definition away from population-incident IBD. Third, the patient journey is incomplete: care delivered elsewhere is invisible, so cancer ascertainment is biased toward this center and censoring means “stopped coming here,” which is differentially related to exposure. Fourth — and most instructive — data-adaptive reduction can reintroduce bias. The lasso, maximizing case/control discrimination, selected exactly the surveillance proxies (endoscopy, odds ratio ≈9) that the covariate audit had excluded as post-exposure descendants of the case definition (Box 1). Addressing fittability and protecting against over-adjustment are in genuine tension, and its resolution must be principled.

## 5. From single-center failure to a workable design

The estimator family extends directly to larger, better-ascertained data; each limitation maps to concrete infrastructure. Multi-site federation using aggregate data meta-analysis (e.g. PCORnet, OHDSI [10]) or emerging platforms for securely analyzing patient-level data [11], are privacy preserving and the key to overcome problems of sparsity, size, and cohort representativeness. Disease and outcome registries solve ascertainment structurally: SEER and corresponding state-wide cancer registries capture cancers regardless of where they are diagnosed, the National Death Index resolves competing-risk mortality, and approximately closed systems like the Veterans Health Administration eliminate informative presence by construction. Claims sources (Optum, MarketScan, Medicare) address the rare × rare × long-follow-up problem at scale, and the strongest design is hybrid — claims for cohort identification and long-term outcomes, EHR for richer baseline covariates on a linkable subset. Two design refinements follow directly from our findings: pre-cancerous proximal endpoints (cervical CIN2/3, endometrial hyperplasia, colon adenomas) that are higher-incidence and shorter-horizon, and a guaranteed-fit reference leg plus a positive-control pass/fail floor that halts a study before it reports an uninterpretable null.

## 6. Conclusion

### what this means for real-world causal inference

The central lesson is that the usability of real-world data for causal inference is a property of the data-design interface, not of the data alone. A warehouse can be large, clean, and well-governed and still sit outside the operating envelope of the estimator a protocol specifies — and nothing in a conventional Table 1 or a balance plot [8] will reveal it. Our cohort achieved near-perfect covariate balance and was still incapable of supporting its own primary analysis.

Three implications follow. Feasibility is an identification question, not a computational one: “does the estimand exist, and can it be resolved?” must be asked with operating characteristics before the cohort is built, and positivity, event count, and covariate dimension belong in the pre-registration alongside the estimand. A positive control with a pre-specified pass/fail floor should be mandatory — a design that cannot recover a known effect cannot interpret an unknown one. And inestimability, reported honestly, is a scientific result: reporting a point estimate from this cohort would have manufactured false confidence, whereas reporting why it cannot be estimated — with a reproducible failure-mode taxonomy and a controlled two-constraint experiment — directly shapes the next, adequately powered study. Modern causal-inference methods are necessary for credible RWE, but they are not sufficient; they must be paired with feasibility gating, positive-control discipline, covariate-audit rigor, and, when a single center cannot supply the events, the federation, registry, and claims infrastructure that can.

#### Box 1.

**The over-adjustment trap — the reconciliation gate at work.**

To test whether the covariate panel was the binding constraint at moderate N, we replaced the 113-covariate panel with a lasso-selected core. Exactly two covariates survived: endoscopy/colonoscopy count (odds ratio ≈9 — the dominant predictor of IBD case status) and mammography screening (weak). Reducing to this core unblocked the entire estimator family: the first complete triangulation, the first fitting primary estimator, the first directionally correct positive control.

But the exposure-leakage audit had explicitly classified endoscopy as post-exposure — to be absorbed by the censoring model, never used as a baseline confounder — because the IBD case definition is, in effect, defined by who got scoped. Adjusting on it therefore conditions on a descendant of exposure: collider bias. A data-adaptive selector that maximizes case/control discrimination chose precisely the covariate a careful causal audit forbids. The reconciliation gate surfaced this tension rather than letting the pipeline commit it silently — illustrating why predictive and causal variable selection are not interchangeable, and why automated RWE pipelines need a human-readable audit of what was adjusted for and why.

## Data Availability

The cohort builder, estimator pipeline, and design-based comparator, together with the protocol, per-run audit trails, and the reconciliation log, are archived with the study. Patient-level extracts remain in the UCSF Clinical Data Warehouse under institutional governance. Software: R 4.4.0; concrete 1.0.5 and survtmle 1.1.1 (source builds); EmpiricalCalibration 3.1.4; SuperLearner 2.0.29; glmnet 4.1.8; ranger 0.16.0. A copy of the full protocol and analytical code are available on GitHub (https://github.com/rwelab) and in the supplemental files.

## Data and code availability

This study was exempted from IRB oversight due to the use of deidentified patient data. All tables derive from aggregate estimator outputs and cohort-diagnostic summaries. The cohort builder, estimator pipeline, and design-based comparator, together with the protocol, per-run audit trails, and the reconciliation log, are archived with the study. Patient-level extracts remain in the UCSF Clinical Data Warehouse under institutional governance. Software: R 4.4.0; concrete 1.0.5 and survtmle 1.1.1 (source builds); EmpiricalCalibration 3.1.4; SuperLearner 2.0.29; glmnet 4.1.8; ranger 0.16.0. A copy of the full protocol and analytical code are available on GitHub (https://github.com/rwelab) and in the supplemental files.

## Funding and disclosures

This publication is supported by the Food and Drug Administration (FDA) of the U.S. Department of Health and Human Services (HHS) as part of a financial assistance award Center of Excellence in Regulatory Science and Innovation grant to University of California, San Francisco, U01FD005978 totaling $350,000. The contents are those of the author(s) and do not necessarily represent the official views of, nor an endorsement, by FDA/HHS, or the U.S. Government. The authors thank the UCSF AI Tiger Team, Academic Research Services, Research Information Technology, and the Chancellor’s Task Force for Generative AI for their software development, analytical, and technical support related to the use of Versa API gateway (the UCSF secure implementation of large language models and generative AI via API gateway). We thank Artur Belov at the FDA for his contributions to this work. We further thank the Facility for Advanced Computing (FAC) at UCSF for access to compute and data storage resources. The views expressed are those of the authors and do not necessarily reflect those of the FDA.

VAR’s research is partially funded by grants to UCSF from the following for profit companies: Merck, Genentech, Johnson & Johnson, Mitsubishi Tanabe, and Sanofi. He is a scientific advisor to ZebraMD and Data Unite. All authors report that no actual conflicts of interest exist.

This article reflects the best judgement of the authors and should not be construed to represent FDA’s views or policy.

