## Supplementary material for "When a Tertiary-Center EHR Cannot Support Its Own Protocol: Methodologic Lessons for Making Real-World Data Usable for Causal Inference": concrete_adapter.R

```
###############################################################################
# concrete_adapter.R — concrete VERSION ADAPTER [NOTE B] + Cox-form Model build.
#
# Ported from estimator_pipeline.R §4. Maps our canonical concrete spec onto
# whatever the installed concrete release exposes, builds the Cox-form hazard
# Model list (NOTE A enforced), and asserts no RF/RSF leaked into a hazard slot.
#
# Canonical spec:
#   DataTable, EventTime, EventType, Treatment, Intervention(=makeITT, 0 vs 1),
#   TargetTime, TargetEvent, Model (named Cox-form hazards + RF propensity),
#   CVFolds.  -> returns a "ConcreteArgs" object ready for doConcrete().
###############################################################################

`%||%` <- function(a, b) if (is.null(a) || length(a) == 0L) b else a

# ===========================================================================
# concrete makeITT() Intervention helper
# ===========================================================================
# makeITT() returns the Intervention list for a single binary point treatment
# (contrast A=1 vs A=0). Signature is stable; call with no args if possible,
# else tolerate makeITT(<n levels>).
concrete_make_itt <- function() {
  itt_fun <- tryCatch(get("makeITT", envir = asNamespace("concrete")),
                      error = function(e) NULL)
  if (is.null(itt_fun))
    stop("[NOTE B] concrete::makeITT not found in installed version; ",
         "inspect ?concrete::formatArguments for the Intervention helper.")
  fmls <- names(formals(itt_fun))
  if (length(fmls) == 0L) return(itt_fun())
  out <- tryCatch(itt_fun(), error = function(e) NULL)
  if (is.null(out)) out <- tryCatch(itt_fun(2L), error = function(e) NULL)
  if (is.null(out))
    stop("[NOTE B] could not construct makeITT() Intervention; installed ",
         "formals: ", paste(fmls, collapse = ", "))
  out
}

# ===========================================================================
# concrete_format_args — the NOTE [B] version adapter
# ===========================================================================
# Probes the installed formals() of formatArguments() and maps our canonical
# names onto whatever the version expects. Errors loudly with the installed
# signature if a required slot is absent.
concrete_format_args <- function(d, covars, model, target_event, horizons,
                                 cv_folds, CFG) {
  fa <- tryCatch(get("formatArguments", envir = asNamespace("concrete")),
                 error = function(e) NULL)
  if (is.null(fa))
    stop("[NOTE B] concrete::formatArguments not found -- installed concrete ",
         "predates the CRAN 1.0.x API. Update concrete or adapt the adapter.")
  fn <- names(formals(fa))

  # canonical -> known alias sets across releases
  pick <- function(aliases) aliases[aliases %in% fn][1]
  a_data <- pick(c("DataTable", "data", "Data"))
  a_time <- pick(c("EventTime", "TimeNum", "Time"))
  a_type <- pick(c("EventType", "EventNum", "Event"))
  a_trt  <- pick(c("Treatment", "Trt"))
  a_int  <- pick(c("Intervention", "Interventions"))
  a_tt   <- pick(c("TargetTime", "TargetTimes"))
  a_te   <- pick(c("TargetEvent", "TargetEvents"))
  a_mod  <- pick(c("Model", "Models"))
  a_cv   <- pick(c("CVArg", "CrossFitArg", "CVFolds", "NumFolds"))
  a_id   <- pick(c("ID", "Id", "id"))
  miss   <- c(data = a_data, time = a_time, type = a_type, trt = a_trt,
              tt = a_tt, te = a_te, mod = a_mod)
  if (any(is.na(miss)))
    stop("[NOTE B] formatArguments() signature unrecognised; installed ",
         "formals = {", paste(fn, collapse = ", "), "}. Map them in ",
         "concrete_format_args().")

  args <- list()
  args[[a_data]] <- d
  args[[a_time]] <- "time"
  args[[a_type]] <- "event"
  args[[a_trt]]  <- "A"
  args[[a_tt]]   <- horizons
  args[[a_te]]   <- target_event
  args[[a_mod]]  <- model
  if (!is.na(a_int)) args[[a_int]] <- concrete_make_itt()
  # [NOTE B] concrete 1.0.5 getID(ID=NULL) creates a synthetic "ID" column and
  # interacts with setcolorder/structure to silently corrupt the Treatment
  # column values (observed: DT$A became Wt_age_at_index values after
  # formatDataTable). Always pass the cohort's `id` column explicitly so the
  # synthetic-ID path is skipped.
  if (!is.na(a_id) && "id" %in% names(d)) args[[a_id]] <- "id"
  if (!is.na(a_cv)) {
    args[[a_cv]] <- if (a_cv %in% c("CVArg", "CrossFitArg"))
                      list(V = cv_folds) else cv_folds
  }
  # [NOTE B] concrete 1.0.5's RenameCovs=TRUE (default) substitutes covariate
  # names to L1..Lk, but its formula-rewriting mishandles backticked names and
  # ns(X, df=k):Y interactions, producing parse-broken Cox specs (stray ')').
  # Disable internal renaming -- our Cox-form RHS is already backtick-safe.
  if ("RenameCovs" %in% fn) args[["RenameCovs"]] <- FALSE
  # Silence concrete's per-TMLE-step update trace (thousands of lines on small
  # cohorts that oscillate near convergence); set Verbose=FALSE if the installed
  # version exposes it. The run is unchanged -- only the console trace is muted.
  if ("Verbose" %in% fn) args[["Verbose"]] <- FALSE
  # covariates: some versions infer from non-reserved columns; pass if accepted.
  a_cov <- pick(c("CovNames", "Covariates"))
  if (!is.na(a_cov)) args[[a_cov]] <- covars

  do.call(fa, args)
}

# ===========================================================================
# build_concrete_model — Cox-form hazards + RF-allowed propensity [NOTE A/B]
# ===========================================================================
# concrete 1.0.5 makeModelList() consumes hazard slots as named lists of
# formula objects carrying class "Lrnr.Cox" + attr "NameChecked" (cf.
# concrete:::makeModelList — formulas have form Surv(time, event == j) ~ rhs,
# one per cause/censoring j). Building them ourselves with that exact shape so
# concrete accepts the Cox-form library without auto-replacing it with default
# SuperLearner xgboost/glmnet. The propensity g = P(A=1|W) is a CLASSIFICATION
# nuisance (not a conditional hazard), so RF/ranger IS allowed there [§7].
build_concrete_model <- function(rhs, causes_present, CFG) {
  mk_cox_lrnr <- function(j) {
    f <- stats::as.formula(paste0("Surv(time, event == ", j, ") ~ ", rhs))
    attr(f, "NameChecked") <- TRUE
    class(f) <- union("Lrnr.Cox", class(f))
    f
  }
  prop_lib   <- c("SL.glmnet", "SL.ranger", "SL.glm")  # RF allowed for g [§7]
  m <- list()
  m[[CFG$CONCRETE_TRT_KEY]] <- prop_lib       # g = P(A=1|W) (classification)
  m[["0"]]         <- list(Flex = mk_cox_lrnr(0))                  # censoring
  for (cz in causes_present)
    m[[as.character(cz)]] <- list(Flex = mk_cox_lrnr(cz))          # cause haz
  m
}

# ===========================================================================
# assert_concrete_cox_only [§7 CHECK + NOTE A]
# ===========================================================================
# Assert no RF/RSF leaked into a hazard slot. RF only permitted in the
# treatment/propensity slot (keyed by CFG$CONCRETE_TRT_KEY).
assert_concrete_cox_only <- function(model, CFG) {
  banned <- c("SL.ranger", "SL.randomForest", "SL.rfsrc", "ranger", "rfsrc",
              "randomForest", "RSF")
  for (slot in names(model)) {
    if (identical(slot, CFG$CONCRETE_TRT_KEY)) next  # RF allowed in g only
    spec <- model[[slot]]
    flat <- unlist(lapply(spec, function(x)
              if (is.list(x)) deparse(x$model %||% x) else as.character(x)))
    if (any(vapply(banned, function(b) any(grepl(b, flat, fixed = TRUE)),
                   logical(1))))
      stop("[§7/NOTE A] non-Cox learner in concrete hazard slot '", slot,
           "'. Hazards must be Cox-form; RF only allowed in 'Treatment'.")
  }
  invisible(TRUE)
}
```
