## Supplementary material for "When a Tertiary-Center EHR Cannot Support Its Own Protocol: Methodologic Lessons for Making Real-World Data Usable for Causal Inference": config.R

```
###############################################################################
# config.R — read a study YAML into the CFG list the estimator legs consume.
#
# The SAME yaml that drives the Python cohort builder drives the estimator.
# This file is the one place that knows the yaml shape; legs read CFG fields.
# Field names mirror the original Protocol v3.0 estimator so leg code is a
# faithful, generalized port (section provenance kept as [§n] in comments).
###############################################################################

`%||%` <- function(a, b) if (is.null(a) || length(a) == 0L) b else a

# Build CFG from a parsed yaml list + runtime path overrides.
build_cfg <- function(y, cohort_dir = ".", out_dir = "estimator_outputs") {
  des <- y$design       %||% list()
  est <- y$estimator    %||% list()
  oc  <- y$outcomes
  cov <- y$covariates   %||% list()

  horizons <- as.numeric(des$horizons_years %||% c(5, 7))

  # [§9 finding] concrete::getTargetTime() refuses target times past the last
  # observed event; clip Leg 1 to the smallest design horizon. Legs 2/3/4
  # extrapolate flat and report all horizons.
  horizons_leg1 <- min(horizons)

  # negative controls -> list(name, code, channel)
  ncs <- lapply(oc$negative_controls %||% list(), function(n)
    list(name = n$name,
         code = paste(unlist(n$code_prefixes), collapse = "/"),
         channel = n$channel %||% ""))

  # pre-spec interactions: yaml gives list of 2-vectors -> list(list(a,b))
  inter <- lapply(est$prespec_interactions %||% list(), function(p)
    list(a = p[[1]], b = p[[2]]))

  # forbidden covariate tokens for the leak guard (defense in depth) [§4]
  forbidden <- tolower(unlist(cov$forbidden_tokens %||% character(0)))

  lasso <- est$lasso_reduce %||% list()

  CFG <- list(
    SEED               = as.integer(des$seed %||% 42L),
    HORIZONS           = horizons,
    HORIZONS_LEG1      = horizons_leg1,
    CV_FOLDS           = as.integer(est$cv_folds %||% 10L),
    CV_FOLDS_FALLBACK  = as.integer(est$cv_folds_fallback %||% 5L),
    GRID_MONTHS        = as.integer(est$grid_months %||% 6L),
    GRID_MONTHS_FALLBACK = as.integer(est$grid_months_fallback %||% 12L),
    CAUSE_OUTCOME      = as.integer(est$cause_outcome %||% 1L),
    CAUSE_SURGERY      = as.integer(est$cause_surgery %||% 2L),
    CAUSE_DEATH        = as.integer(est$cause_death   %||% 3L),
    PRESPEC_INTERACTIONS = inter,
    NS_DF              = as.integer(est$ns_df %||% 3L),
    CONT_UNIQUE_MIN    = as.integer(est$cont_unique_min %||% 10L),
    # concrete keys the propensity nuisance by the treatment COLUMN name [NOTE B]
    CONCRETE_TRT_KEY   = "A",
    TARGET_COMPOSITE   = oc$composite$name %||% "composite",
    TARGET_COLON       = oc$positive_control$name,     # the positive control
    NEG_CONTROLS       = ncs,
    NC_MIN_EVENTS_PER_ARM = as.integer(est$nc_min_events_per_arm %||% 5L),
    NC_MIN_FOR_NULL    = as.integer(est$nc_min_for_null %||% 4L),
    FEASIBILITY_SUBSAMPLE_PAIRS = as.integer(est$feasibility_subsample_pairs %||% 100L),
    FEASIBILITY_MAX_MINUTES     = as.numeric(est$feasibility_max_minutes %||% 600),
    FALLBACK = list(
      cv_folds_5           = FALSE,
      survtmle_grid_annual = FALSE,
      parallel_nc          = FALSE,
      lighter_calibration  = FALSE
    ),
    N_BOOT             = as.integer(est$n_boot %||% 200L),
    LEGS               = as.character(est$legs %||%
                          c("leg1_concrete","leg2_survtmle",
                            "leg3_weighted_aj","leg4_km_reference")),
    POSITIVE_CONTROL_FLOOR = isTRUE(est$positive_control_floor %||% TRUE),
    LASSO = list(
      enabled = isTRUE(lasso$enabled %||% FALSE),
      exclude_surveillance_proxies = isTRUE(lasso$exclude_surveillance_proxies %||% TRUE)
    ),
    SURVEILLANCE_PROXIES = as.character(cov$surveillance_proxies %||% character(0)),
    FORBIDDEN_TOKENS   = forbidden,
    MEDIATOR_COMPONENTS = as.character(oc$composite$mediator_components %||% character(0)),

    # --- I/O (resolved against cohort_dir) ---
    IN_NOREPLACE   = file.path(cohort_dir, "matched_cohort_noreplace_locked.rds"),
    IN_WITHREPLACE = file.path(cohort_dir, "matched_cohort_withreplace_locked.rds"),
    OUT_DIR        = out_dir,
    STUDY_ID       = y$study$id %||% "study"
  )
  CFG$LEG3_SCRIPT <- file.path(dirname(sys_script_dir()), "R", "leg3_weighted_aj.R")
  CFG
}

# best-effort path to this script's directory (so leg3 can be source()d)
sys_script_dir <- function() {
  a <- commandArgs(FALSE)
  f <- sub("^--file=", "", a[grep("^--file=", a)])
  if (length(f)) return(normalizePath(dirname(f)))
  getwd()
}

load_cfg <- function(path, cohort_dir = ".", out_dir = "estimator_outputs") {
  if (!requireNamespace("yaml", quietly = TRUE))
    stop("package 'yaml' is required to read the study config; install.packages('yaml')")
  # Read as UTF-8 EXPLICITLY. Study YAMLs carry UTF-8 (section signs, en-dashes,
  # >=, x) in their comments; yaml::read_yaml() -> readLines() chokes on those
  # under a non-UTF-8 locale (e.g. LC_CTYPE=C) and silently returns an empty
  # config, which would fall back to defaults. An explicit UTF-8 connection makes
  # the read locale-independent; the guard below makes a bad parse loud, never
  # silent (reconciliation posture: surface, do not paper over).
  con <- file(path, encoding = "UTF-8")
  on.exit(close(con))
  y <- yaml::yaml.load(paste(readLines(con, warn = FALSE), collapse = "\n"))
  if (is.null(y) || !length(names(y)) ||
      is.null(y$study) || is.null(y$outcomes))
    stop("failed to parse study config '", path, "' (empty/invalid YAML, or ",
         "missing required 'study'/'outcomes' sections).")
  build_cfg(y, cohort_dir = cohort_dir, out_dir = out_dir)
}
```
