## Supplementary material for "When a Tertiary-Center EHR Cannot Support Its Own Protocol: Methodologic Lessons for Making Real-World Data Usable for Causal Inference": design.R

```
###############################################################################
# design.R — flexible Cox-form design + the SuperLearner Cox wrapper.
#
# Ported from estimator_pipeline.R §2 (build_cox_design) and §3 (SL.coxph_flex +
# predict method). Generalized: every study-specific knob (NS_DF,
# CONT_UNIQUE_MIN, PRESPEC_INTERACTIONS) comes from CFG — no hard-coded columns.
#
# [§7 + NOTE A] Flexibility lives INSIDE the Cox form: natural cubic splines on
# continuous covariates + a SHORT pre-registered interaction list (SAP, not a
# tuning knob). Binary covariates enter linearly. This is what lets the concrete
# primary stay Cox-only (RSF cannot enter the concrete hazard library) while
# still being flexible.
###############################################################################

suppressPackageStartupMessages({
  library(data.table)
  library(survival)
  library(splines)
})

`%||%` <- function(a, b) if (is.null(a) || length(a) == 0L) b else a

# ===========================================================================
# FLEXIBLE COX-FORM DESIGN  [§7 + NOTE A]
# ===========================================================================
# Returns the RHS string used to build the cause-specific Cox formulas, plus
# the continuous/binary covariate split. Continuous = > CFG$CONT_UNIQUE_MIN
# distinct values.
build_cox_design <- function(covars, dat, CFG) {
  is_cont <- vapply(covars, function(v)
                data.table::uniqueN(dat[[v]]) > CFG$CONT_UNIQUE_MIN, logical(1))
  cont_covars <- covars[is_cont]
  bin_covars  <- covars[!is_cont]

  # [§9 reconciliation-gate fix] backtick-quote every column-name reference so
  # non-syntactic names parse as identifiers, not arithmetic. The locked cohort
  # can contain one-hot columns with a hyphen (e.g. `Wt_insurance_type_Self-Pay`);
  # without quoting, str2lang() reads the hyphen as subtraction. Mechanical —
  # identical formula for syntactic names.
  spline_terms <- if (length(cont_covars))
      sprintf("ns(`%s`, df = %d)", cont_covars, CFG$NS_DF) else character(0)

  # keep only pre-registered interactions whose BOTH base columns exist; if a
  # continuous base var is spline-expanded, interact the spline with the other.
  inter <- character(0)
  for (pr in CFG$PRESPEC_INTERACTIONS) {
    a <- pr$a; b <- pr$b
    if (!(a %in% covars) || !(b %in% covars)) next     # graceful skip
    ta <- if (a %in% cont_covars) sprintf("ns(`%s`, df = %d)", a, CFG$NS_DF) else paste0("`", a, "`")
    tb <- if (b %in% cont_covars) sprintf("ns(`%s`, df = %d)", b, CFG$NS_DF) else paste0("`", b, "`")
    inter <- c(inter, paste0(ta, ":", tb))
  }
  bin_terms <- if (length(bin_covars)) sprintf("`%s`", bin_covars) else character(0)
  rhs <- paste(c(spline_terms, bin_terms, inter), collapse = " + ")
  if (!nzchar(rhs)) rhs <- "1"
  list(rhs = rhs, cont = cont_covars, bin = bin_covars)
}

# ===========================================================================
# SuperLearner Cox wrapper (REAL; replaces the previous stop() stub)
# ===========================================================================
# Valid SL contract: SL.<name>(Y, X, newX, family, obsWeights, ...) returns
# list(pred, fit) with a predict.SL.<name>() method. Y is a 2-col matrix /
# Surv (time, status). Used by survtmle's Cox option and as the canonical
# Cox-form template the concrete Model formulas mirror. NOT passed to the
# concrete hazard slots (concrete hazards are Cox-form *Model formulas*,
# specified in build_concrete_model() — see NOTE A).
SL.coxph_flex <- function(Y, X, newX, family, obsWeights = rep(1, nrow(X)),
                          ns_df = 3L, ...) {
  if (is.null(dim(Y))) stop("SL.coxph_flex expects a Surv/2-col (time,status) Y")
  ftime  <- as.numeric(Y[, 1L]); fstat <- as.numeric(Y[, 2L])
  is_cont <- vapply(seq_len(ncol(X)),
                    function(j) length(unique(X[, j])) > 10L, logical(1))
  nm <- colnames(X) %||% paste0("V", seq_len(ncol(X)))
  terms <- ifelse(is_cont, sprintf("splines::ns(%s, df = %d)", nm, ns_df), nm)
  fml <- stats::as.formula(paste("survival::Surv(ftime, fstat) ~",
                                 paste(terms, collapse = " + ")))
  df  <- data.frame(ftime, fstat, X, check.names = FALSE)
  fit <- survival::coxph(fml, data = df, weights = obsWeights,
                         ties = "efron", x = FALSE, y = FALSE)
  # SL needs a scalar risk prediction; use the linear predictor mapped to (0,1).
  lp  <- predict(fit, newdata = data.frame(newX, check.names = FALSE),
                 type = "lp")
  pred <- plogis(lp)
  out  <- list(object = fit, ns_df = ns_df, cols = nm, is_cont = is_cont)
  class(out) <- "SL.coxph_flex"
  list(pred = as.numeric(pred), fit = out)
}

predict.SL.coxph_flex <- function(object, newdata, ...) {
  lp <- predict(object$object,
                newdata = data.frame(newdata, check.names = FALSE),
                type = "lp")
  as.numeric(plogis(lp))
}
```
