## Supplementary material for "When a Tertiary-Center EHR Cannot Support Its Own Protocol: Methodologic Lessons for Making Real-World Data Usable for Causal Inference": diagnostics.R

```
###############################################################################
# diagnostics.R — NEW failure-mode taxonomy classifier (the methods study's
# central diagnostic) + a power note + a diagnostics.json writer.
#
# The methods study found that an underpowered single-center RWE estimand fails
# in a SMALL NUMBER of recurring, mechanistically-distinct ways. Rather than let
# each leg die with an opaque package error, classify_failure() maps the error
# signature to a named failure MODE, a one-line explanation, and a concrete
# remedy. The orchestrator logs the mode whenever a leg fails inside tryCatch.
###############################################################################

suppressPackageStartupMessages({
  library(jsonlite)
})

`%||%` <- function(a, b) if (is.null(a) || length(a) == 0L) b else a

# ---- classify_failure -------------------------------------------------------
# Map an error message (+ the dimensions that drove it) to a failure mode.
# Returns list(mode, explanation, remedy). Signatures are matched
# case-insensitively as fixed substrings / simple patterns.
classify_failure <- function(err_msg, n_events = NA, n_covars = NA,
                             n_ids = NA) {
  m <- tolower(as.character(err_msg %||% ""))
  has <- function(...) {
    pats <- tolower(c(...))
    any(vapply(pats, function(p) grepl(p, m, fixed = TRUE), logical(1)))
  }

  # 1. outcome-event scarcity: events << covariate parameters. Cox/SL indexing
  #    blows up when a design column has no events to estimate it from.
  if (has("get1index", "select less than one element",
          "subscript out of bounds", "rank-deficient", "rank deficient",
          "system is computationally singular",
          "0 (non-na) cases", "non-conformable")) {
    return(list(
      mode = "outcome_event_scarcity",
      explanation = sprintf(paste0("Outcome events (%s) are too few relative ",
        "to the covariate parameters (%s): a cause-specific design column has ",
        "no events to identify it, so the Cox/SL fit indexes an empty slice."),
        .fmt(n_events), .fmt(n_covars)),
      remedy = paste0("Reduce the panel (collapse to a parsimonious ",
        "few-covariate model, e.g. Leg 4) or federate to accrue more events.")))
  }

  # 2. positivity / cell rarity: a treatment x covariate cell is (near) empty,
  #    so a binomial nuisance has a one-class outcome and the SL library drops.
  if (has("all algorithms dropped from library",
          "one binomial class has 1 or 0",
          "one binomial class has fewer than",
          "glm.fit: fitted probabilities numerically 0 or 1",
          "fitted probabilities numerically 0 or 1",
          "no observations", "contrasts can be applied only to factors")) {
    return(list(
      mode = "positivity_cell_rarity",
      explanation = paste0("A treatment x covariate cell is (near) empty: a ",
        "binomial nuisance saw a single outcome class, so every SuperLearner ",
        "candidate was dropped -- a positivity / structural-zero violation."),
      remedy = paste0("Collapse rare cells (coarsen sparse one-hot levels) or ",
        "trim to the overlap region before fitting.")))
  }

  # 3. continuous-covariate degeneracy: a "continuous" covariate is nearly a
  #    point mass, so ns() interior knots collide with the boundary.
  if (has("interior knots match left boundary",
          "interior knots match right boundary",
          "some 'x' values beyond boundary knots",
          "ns() knot", "knots match", "0 df")) {
    return(list(
      mode = "continuous_covariate_degeneracy",
      explanation = paste0("A covariate treated as continuous is effectively a ",
        "point mass: natural-spline interior knots collapsed onto the ",
        "boundary, so ns() could not form a basis."),
      remedy = paste0("Enter point-mass / near-constant covariates LINEARLY ",
        "(or drop them); raise cont_unique_min so they are not spline-",
        "expanded.")))
  }

  # 4. competing-event imbalance: a declared event type is absent, so the
  #    competing-risks machinery has no endpoints of that ftype.
  if (has("no endpoints of type ftype", "no endpoints of type",
          "no events of type", "ftype")) {
    return(list(
      mode = "competing_event_imbalance",
      explanation = paste0("A declared event type has zero observed endpoints ",
        "in (at least) one arm, so the competing-risks estimator has no ftype ",
        "to target."),
      remedy = paste0("Merge the empty competing cause into another (or drop ",
        "it from the cause set) so every declared ftype is observed.")))
  }

  # else: unrecognized.
  list(mode = "other",
       explanation = paste0("Unclassified failure: ",
         substr(as.character(err_msg %||% ""), 1, 240)),
       remedy = paste0("Inspect the raw error; if recurrent, add its signature ",
         "to classify_failure()."))
}

# ---- power_note -------------------------------------------------------------
# Rough events-needed-to-resolve-a-1-point-RD note. A risk difference is
# resolved when its CI half-width is below the target (here 1 percentage
# point = 0.01). CI half-width scales like 1/sqrt(events), so to shrink the
# current half-width by factor f you need ~f^2 times the events ("~4x rule":
# halving the CI needs ~4x the events). Returns list(events, ci_halfwidth,
# target_halfwidth, factor_needed, events_needed, note).
power_note <- function(events, ci_halfwidth, target_halfwidth = 0.01) {
  events <- suppressWarnings(as.numeric(events))
  hw     <- suppressWarnings(as.numeric(ci_halfwidth))
  if (!is.finite(events) || events <= 0 || !is.finite(hw) || hw <= 0) {
    return(list(events = events, ci_halfwidth = hw,
                target_halfwidth = target_halfwidth,
                factor_needed = NA_real_, events_needed = NA_real_,
                note = paste0("Power note unavailable (need a finite positive ",
                              "event count and CI half-width).")))
  }
  f  <- hw / target_halfwidth                 # how much the half-width must shrink
  en <- ceiling(events * f^2)                 # ~ (1/sqrt(N)) scaling
  list(events = events, ci_halfwidth = hw, target_halfwidth = target_halfwidth,
       factor_needed = f, events_needed = en,
       note = sprintf(paste0("To resolve a %.0f-point RD (CI half-width <= ",
         "%.3f) from the current half-width %.3f at %d events, you need ~%d ",
         "events (~%.1fx; CI shrinks like 1/sqrt(events), the ~4x rule)."),
         target_halfwidth * 100, target_halfwidth, hw, as.integer(events),
         en, f^2))
}

# ---- write_diagnostics ------------------------------------------------------
# Emit diagnostics.json. `legs` is a list of per-leg diagnostic records (each a
# list, e.g. list(leg, target, status, mode, explanation, remedy, ...)).
# `pc_status` is the positive-control floor verdict (or NULL). `notes` is a
# free-form list of additional notes (e.g. power_note outputs, UNINTERPRETABLE
# flag).
write_diagnostics <- function(json_path, legs, pc_status = NULL, notes = NULL) {
  doc <- list(
    generated_at = format(Sys.time(), "%Y-%m-%dT%H:%M:%S%z"),
    positive_control = pc_status %||% list(status = "not_evaluated"),
    legs = legs %||% list(),
    notes = notes %||% list())
  jsonlite::write_json(doc, path = json_path, auto_unbox = TRUE,
                       pretty = TRUE, null = "null", na = "null")
  invisible(json_path)
}

# small helper for printing NA-safe integers in explanations
.fmt <- function(x) if (is.null(x) || length(x) == 0L || is.na(x))
  "?" else as.character(x)
```
