## Supplementary material for "When a Tertiary-Center EHR Cannot Support Its Own Protocol: Methodologic Lessons for Making Real-World Data Usable for Causal Inference": feasibility.R

```
###############################################################################
# feasibility.R — feasibility gate [§8b]. MANDATORY, run first.
#
# Ported from estimator_pipeline.R §9 (feasibility_gate). Generalized so it
# still runs when the heavy primary isn't available:
#   * time Leg 1 (concrete) on a subsample, extrapolate to the full run, and
#     engage fallback 1 (CV folds -> fallback) if extrapolated minutes exceed
#     CFG$FEASIBILITY_MAX_MINUTES;
#   * if "leg1_concrete" isn't in CFG$LEGS OR the concrete package isn't
#     installed, time Leg 4 (the always-fits reference) instead so the gate
#     still produces a timing estimate.
#
# Returns list(ok, subsample_secs, extrap_full_min, timed_leg).
###############################################################################

suppressPackageStartupMessages({
  library(data.table)
})

`%||%` <- function(a, b) if (is.null(a) || length(a) == 0L) b else a

feasibility_gate <- function(dat, covars, CFG) {
  npair <- CFG$FEASIBILITY_SUBSAMPLE_PAIRS
  ids   <- unique(dat$id)
  sub   <- dat[id %in% sample(ids, min(npair * 2L, length(ids)))]
  dv    <- target_view(sub, CFG$TARGET_COMPOSITE, CFG)

  # Decide which leg to time: Leg 1 if requested AND concrete is installed;
  # otherwise Leg 4 (guaranteed-fit reference) so the gate always runs.
  leg1_wanted    <- "leg1_concrete" %in% CFG$LEGS
  concrete_ok    <- requireNamespace("concrete", quietly = TRUE)
  time_leg1      <- leg1_wanted && concrete_ok

  t0 <- Sys.time()
  if (time_leg1) {
    timed_leg <- "leg1_concrete"
    ok <- tryCatch({
      run_leg1_concrete(dv, covars, CFG$TARGET_COMPOSITE, CFG,
                        cv_folds = max(2L, CFG$CV_FOLDS %/% 2L),
                        bootstrap = FALSE); TRUE
    }, error = function(e) {
      .feas_log(CFG, "[§8b] feasibility leg1 error: ", conditionMessage(e))
      FALSE })
  } else {
    timed_leg <- "leg4_km_reference"
    if (leg1_wanted && !concrete_ok)
      .feas_log(CFG, "[§8b] concrete not installed -- timing Leg 4 instead of ",
                "Leg 1 for the feasibility gate.")
    ok <- tryCatch({
      run_leg4_km_reference(dv, covars, CFG$TARGET_COMPOSITE, CFG); TRUE
    }, error = function(e) {
      .feas_log(CFG, "[§8b] feasibility leg4 error: ", conditionMessage(e))
      FALSE })
  }
  secs <- as.numeric(difftime(Sys.time(), t0, units = "secs"))

  # extrapolate: (full ids / subsample rows) x (n legs) x (composite + PC + NCs)
  n_legs   <- max(1L, length(CFG$LEGS))
  n_runs   <- n_legs * (2 + length(CFG$NEG_CONTROLS))
  denom    <- max(nrow(dv), 1L)
  extrap_min <- secs * (length(ids) / denom) * n_runs / 60

  .feas_log(CFG,
    sprintf("[§8b] feasibility: %d-pair subsample %s %.1fs ok=%s ; ",
            npair, timed_leg, secs, ok),
    sprintf("extrapolated full run ~%.0f min (legs x outcomes).", extrap_min))

  list(ok = ok, subsample_secs = secs, extrap_full_min = extrap_min,
       timed_leg = timed_leg)
}

# Lightweight logger: write to CFG$OUT_DIR/run_log.txt if available, else cat.
.feas_log <- function(CFG, ...) {
  msg <- sprintf("[%s] %s\n", format(Sys.time()), paste0(..., collapse = ""))
  rl <- tryCatch(file.path(CFG$OUT_DIR, "run_log.txt"), error = function(e) NULL)
  if (!is.null(rl) && dir.exists(dirname(rl)))
    cat(msg, file = rl, append = TRUE)
  else cat(msg)
}
```
