## Supplementary material for "When a Tertiary-Center EHR Cannot Support Its Own Protocol: Methodologic Lessons for Making Real-World Data Usable for Causal Inference": io.R

```
###############################################################################
# io.R — load the locked cohorts + universal CHECKS [§4,§6,§7].
#
# LOCKED-COHORT SCHEMA (written by the Python cohort builder, read here):
#   id        durable patient id (unique under no-replacement [§7])
#   match_id  Stage-2 pair id
#   A         exposure (1) / control (0)
#   Wt_*      leak-audited baseline covariates [§4]
#   per target X in {composite, <positive_control>, nc_<each NC>}:
#     time_X    follow-up YEARS from analysis_time_zero (post-lag reset) [§6]
#     event_X   0 cens | 1 outcome | 2 surgery* | 3 death   (*composite/PC only)
###############################################################################

suppressPackageStartupMessages({
  library(data.table)
})

# Format-flexible reader: the builder may emit .rds / .parquet / .csv.
read_locked <- function(stem) {
  stem <- sub("\\.(rds|parquet|csv)$", "", stem)
  if (file.exists(paste0(stem, ".rds")))
    return(as.data.table(readRDS(paste0(stem, ".rds"))))
  if (file.exists(paste0(stem, ".parquet")) &&
      requireNamespace("arrow", quietly = TRUE))
    return(as.data.table(arrow::read_parquet(paste0(stem, ".parquet"))))
  if (file.exists(paste0(stem, ".csv")))
    return(data.table::fread(paste0(stem, ".csv")))
  stop("locked cohort not found for stem '", stem,
       "' (.rds/.parquet/.csv all missing) -- run the cohort builder first.")
}

# Load + validate a locked cohort. CFG supplies FORBIDDEN_TOKENS (the §4 leak
# guard) so the audit is study-specific without code edits.
load_cohort <- function(path, CFG, replacement = FALSE) {
  dat <- read_locked(path)
  req <- c("id", "match_id", "A")
  stopifnot(all(req %in% names(dat)))
  stopifnot(all(dat$A %in% c(0L, 1L)))

  covars <- grep("^Wt_", names(dat), value = TRUE)
  stopifnot(length(covars) >= 1L)

  # [§4 CHECK] no leaked covariate reaches any learner (config-driven tokens)
  toks <- CFG$FORBIDDEN_TOKENS %||% character(0)
  if (length(toks)) {
    lc  <- tolower(covars)
    hit <- covars[vapply(lc, function(v)
              any(vapply(toks, function(t) grepl(t, v, fixed = TRUE),
                         logical(1))), logical(1))]
    if (length(hit))
      stop("[§4 leak audit] forbidden covariates present: ",
           paste(hit, collapse = ", "),
           " -- these are exposure proxies / structural markers and must not ",
           "be confounders. Fix the cohort builder or the config.")
  }

  # [§9 fix] sanitize non-syntactic Wt_* names so SL formula interfaces (ranger,
  # glm, glmnet) accept them. make.names() is a no-op for already-syntactic names.
  if (!identical(make.names(covars, unique = TRUE), covars)) {
    safe <- make.names(covars, unique = TRUE)
    data.table::setnames(dat, covars, safe)
    covars <- safe
  }

  # [§7 CHECK] without-replacement => every id in exactly one pair-row
  if (!replacement && data.table::uniqueN(dat$id) != nrow(dat))
    stop("[§7] without-replacement cohort has a reused id (uniqueN(id)=",
         data.table::uniqueN(dat$id), " vs nrow=", nrow(dat),
         ") -- control reuse => clustered => concrete IC variance invalid.")

  list(dat = dat, covars = covars)
}

# (time_X, event_X) extractor + per-target clock CHECKS [§6].
target_view <- function(dat, target, CFG) {
  tcol <- paste0("time_",  target)
  ecol <- paste0("event_", target)
  stopifnot(all(c(tcol, ecol) %in% names(dat)))
  d <- copy(dat)
  d[, `:=`(time = as.numeric(get(tcol)), event = as.integer(get(ecol)))]
  d <- d[!is.na(time) & !is.na(event)]
  if (nrow(d) && min(d$time) <= 0)
    stop("[§6] target '", target, "' has time<=0 after reset -- the lag must ",
         "remove pre-analysis_time_zero events AND person-time.")
  valid <- if (target %in% c(CFG$TARGET_COMPOSITE, CFG$TARGET_COLON))
             0:3 else c(0L, 1L, 3L)
  stopifnot(all(d$event %in% valid))
  d
}
```
