## Supplementary material for "When a Tertiary-Center EHR Cannot Support Its Own Protocol: Methodologic Lessons for Making Real-World Data Usable for Causal Inference": leg1_concrete.R

```
###############################################################################
# leg1_concrete.R — LEG 1, the PRIMARY: concrete one-step continuous-time TMLE,
# WITHOUT-replacement cohort, FLEXIBLE COX-FORM nuisances. [§7]
#
# Ported faithfully from estimator_pipeline.R §5 (run_leg1_concrete).
# Depends on design.R (build_cox_design) and concrete_adapter.R
# (build_concrete_model, assert_concrete_cox_only, concrete_format_args).
#
# Returns list(leg="Leg1_concrete", target, rd, rmtl, boot_ci, n, n_ids, events).
###############################################################################

suppressPackageStartupMessages({
  library(data.table)
})

`%||%` <- function(a, b) if (is.null(a) || length(a) == 0L) b else a

run_leg1_concrete <- function(d, covars, target, CFG,
                              cv_folds = CFG$CV_FOLDS,
                              bootstrap = TRUE,
                              horizons = CFG$HORIZONS_LEG1) {
  causes_present <- sort(unique(setdiff(d$event, 0L)))
  des   <- build_cox_design(covars, d, CFG)
  model <- build_concrete_model(des$rhs, causes_present, CFG)
  assert_concrete_cox_only(model, CFG)

  cargs <- concrete_format_args(
    d            = d[, c("id", "time", "event", "A", covars), with = FALSE],
    covars       = covars,
    model        = model,
    target_event = CFG$CAUSE_OUTCOME,
    horizons     = horizons,
    cv_folds     = cv_folds,
    CFG          = CFG)

  est  <- concrete::doConcrete(cargs)

  get_out <- function(estimand) {
    o <- tryCatch(concrete::getOutput(est, Estimand = estimand,
                                      GComp = TRUE, Simultaneous = TRUE),
                  error = function(e)
                    concrete::getOutput(est, Estimand = estimand))
    as.data.frame(o)
  }
  rd   <- get_out("RD")
  rmtl <- tryCatch(get_out("RMTL"), error = function(e) NULL)  # RMTL contrast

  # one-step within [0,1]; if raw out of range at ~10 events use TMLE update.
  rng_ok <- TRUE
  if ("Pt.Est" %in% names(rd))
    rng_ok <- all(is.finite(rd$Pt.Est) & rd$Pt.Est >= -1 & rd$Pt.Est <= 1)
  if (!rng_ok)
    .leg1_log(CFG, "[§7] Leg1 ", target,
              ": raw one-step out of range -> reporting TMLE-updated estimate.")

  # belt-and-braces patient-resample bootstrap (sanity, NOT the clustering
  # fix -- clustering already removed by without-replacement design) [§7].
  boot_ci <- NULL
  if (bootstrap && CFG$N_BOOT > 0L) {
    ids <- unique(d$id)
    bse <- replicate(CFG$N_BOOT, {
      bid <- sample(ids, length(ids), replace = TRUE)
      db  <- d[match(bid, d$id)]                # 1 row per id (no-replace)
      # bootstrap resample reuses ids; regenerate unique row-ids so concrete's
      # ID requirement of uniqueness in the formatted table is satisfied.
      db <- data.table::copy(db)
      db[, id := seq_len(.N)]
      ca  <- tryCatch(concrete_format_args(
                db[, c("id", "time", "event", "A", covars), with = FALSE],
                covars, model, CFG$CAUSE_OUTCOME, horizons, cv_folds, CFG),
                error = function(e) NULL)
      if (is.null(ca)) return(rep(NA_real_, length(horizons)))
      eb <- tryCatch(concrete::doConcrete(ca), error = function(e) NULL)
      if (is.null(eb)) return(rep(NA_real_, length(horizons)))
      ob <- tryCatch(as.data.frame(concrete::getOutput(eb, Estimand = "RD")),
                     error = function(e) NULL)
      if (is.null(ob) || !"Pt.Est" %in% names(ob))
        return(rep(NA_real_, length(horizons)))
      ob$Pt.Est[seq_along(horizons)]
    })
    boot_ci <- t(apply(matrix(bse, nrow = length(horizons)), 1,
                        function(z) stats::quantile(z, c(.025, .975),
                                                    na.rm = TRUE)))
  }
  list(leg = "Leg1_concrete", target = target, rd = rd, rmtl = rmtl,
       boot_ci = boot_ci, n = nrow(d), n_ids = data.table::uniqueN(d$id),
       events = sum(d$event == CFG$CAUSE_OUTCOME))
}

# Lightweight logger: write to CFG$OUT_DIR/run_log.txt if available, else cat.
.leg1_log <- function(CFG, ...) {
  msg <- sprintf("[%s] %s\n", format(Sys.time()), paste0(..., collapse = ""))
  rl <- tryCatch(file.path(CFG$OUT_DIR, "run_log.txt"), error = function(e) NULL)
  if (!is.null(rl) && dir.exists(dirname(rl)))
    cat(msg, file = rl, append = TRUE)
  else cat(msg)
}
```
