## Supplementary material for "When a Tertiary-Center EHR Cannot Support Its Own Protocol: Methodologic Lessons for Making Real-World Data Usable for Causal Inference": leg2_survtmle.R

```
###############################################################################
# leg2_survtmle.R — LEG 2, the SECONDARY: survtmle discrete-time TMLE with
# RANDOM-FOREST nuisances, same without-replacement cohort. [§7]
#
# Ported faithfully from estimator_pipeline.R §6 (run_leg2_survtmle), including
# the survtmle 1.1.1 IC-column naming fix.
#
# Returns list(leg="Leg2_survtmle", target,
#   rd=data.frame(target,horizon_y,risk_ibd,risk_ctrl,rd,se,ci_lo,ci_hi), ...).
###############################################################################

suppressPackageStartupMessages({
  library(data.table)
})

run_leg2_survtmle <- function(d, covars, target, CFG,
                              grid_months = CFG$GRID_MONTHS) {
  dd <- copy(d)
  hb  <- ceiling(max(CFG$HORIZONS) * 12 / grid_months)        # last grid bin
  dd[, t_disc := pmin(pmax(ceiling(time * 12 / grid_months), 1L), hb)]
  sl_rf <- c("SL.ranger", "SL.glmnet", "SL.mean")             # RF flexibility
  fit <- survtmle::survtmle(
    ftime      = dd$t_disc,
    ftype      = dd$event,                # 0 cens|1 outcome|2 surg|3 death
    trt        = dd$A,
    adjustVars = as.data.frame(dd[, ..covars]),
    SL.ftime   = sl_rf, SL.ctime = sl_rf, SL.trt = sl_rf,
    method     = "hazard", t0 = hb, returnIC = TRUE)
  # cause-1 cumulative incidence by arm across the grid.
  # [§9 contract reconciliation] survtmle 1.1.1 names $est rows as "<z> <j>"
  # (z=arm, j=cause) and $ic columns as "D.j<j>.z<z>" -- the two slots use
  # different conventions; the original skeleton reused the est convention for
  # ic and indexed undefined columns. Fixed to use survtmle 1.1.1 IC naming.
  ti  <- survtmle::timepoints(fit, times = seq_len(hb))
  grid_pts <- round(CFG$HORIZONS * 12 / grid_months)
  outcome_j <- CFG$CAUSE_OUTCOME
  ic_col <- function(z, j) sprintf("D.j%d.z%d", j, z)
  rows <- lapply(seq_along(CFG$HORIZONS), function(k) {
    tp  <- ti[[grid_pts[k]]]
    est <- tp$est                          # rows: "<z> <j>" (arm cause)
    ic  <- tp$ic                           # cols: "D.j<j>.z<z>"
    r_key <- function(z, j) paste(z, j)
    r1  <- est[r_key(1L, outcome_j), 1]
    r0  <- est[r_key(0L, outcome_j), 1]
    ic1 <- ic[, ic_col(1L, outcome_j)]
    ic0 <- ic[, ic_col(0L, outcome_j)]
    icd <- ic1 - ic0
    se  <- sqrt(stats::var(icd) / length(icd))
    data.frame(target = target, horizon_y = CFG$HORIZONS[k],
               risk_ibd = r1, risk_ctrl = r0, rd = r1 - r0,
               se = se, ci_lo = (r1 - r0) - 1.96 * se,
               ci_hi = (r1 - r0) + 1.96 * se)
  })
  list(leg = "Leg2_survtmle", target = target,
       rd = do.call(rbind, rows), grid_months = grid_months,
       n = nrow(dd), events = sum(dd$event == CFG$CAUSE_OUTCOME))
}
```
