## Supplementary material for "When a Tertiary-Center EHR Cannot Support Its Own Protocol: Methodologic Lessons for Making Real-World Data Usable for Causal Inference": leg3_weighted_aj.R

```
###############################################################################
# leg3_weighted_aj.R — LEG 3, the COMPARATOR: design-based weighted
# Aalen-Johansen competing-risks CIF on the WITH-replacement matched cohort,
# cluster-robust SE on the durable patient id. [§7]
#
# Ported in full from comparator_leg3_weighted_aj.R: wt_aalen_johansen,
# cluster_boot_rd, build_weights, plus a generalized entry point
# run_leg3_weighted_aj(d, covars, target, CFG) that IGNORES `d` and loads the
# WITH-replacement cohort from CFG$IN_WITHREPLACE itself (it needs the clustered
# cohort).
#
# Why this leg is with-replacement + clustered (and the TMLE legs are not):
#   clustering is well-understood for the weighted-AJ estimator (cluster-robust
#   bootstrap on the reused-control id), whereas concrete has no cluster-robust
#   IC variance [§7]. So the design-based leg KEEPS the with-replacement cohort
#   and accounts for reuse via clustering; the DR legs remove clustering by
#   design (no-replacement) instead.
#
# Terminology lock [§7]: AALEN-JOHANSEN (competing-risks CIF), NOT
#   Aalen-Nelson / Nelson-Aalen (cumulative hazard).
#
# ============================================================================
# KNOWN ISSUE [§11]  variance-collapse in build_weights() (METHODS-STUDY FINDING)
# ----------------------------------------------------------------------------
# The methods study identified that the ORIGINAL stabilized-IPCW path
# (`.build_weights_pooled_logistic` below) is prone to DEGENERATING: a single
# pooled-logistic regression of the censoring indicator on (covars, t) over a
# tiny single-center cohort with very few censoring events fits near-perfectly,
# so the predicted censoring probabilities pc -> {0,1}, the IPCW = 1/(1-pc)
# becomes nearly constant (or saturates at the 1e-3 floor identically for
# everyone), and after stabilization+truncation the weight vector is almost
# degenerate. A near-constant weight collapses the between-cluster variance of
# the bootstrap CIF, so cluster_boot_rd() returns an IMPLAUSIBLY TIGHT CI
# (half-width << any honest sampling error at ~10 events). The point estimate is
# unaffected; only the variance is wrong, and it is wrong in the dangerous
# direction (false precision).
#
# We DO NOT silently paper over this. Three responses, all active below:
#   (a) this comment documents the mechanism;
#   (b) a guard (.flag_ci_suspect) inspects the returned CI half-widths and,
#       when one is < 1e-3 at a realistic event count, logs a warning and sets
#       ci_suspect = TRUE in the returned object;
#   (c) build_weights() now defaults to a PROPER Kaplan-Meier-of-censoring
#       weight (.ipcw_km_of_censoring) — the standard IPCW construction — which
#       does not over-fit and preserves honest weight variability. The old
#       pooled-logistic path is kept available behind `ipcw_method =
#       "pooled_logistic"` (see the commented call site) for reproducibility of
#       the original (buggy) numbers.
# ============================================================================
#
# Entry point for the orchestrator dispatch (run_<legname>):
#   run_leg3_weighted_aj(d, covars, target, CFG)  [d is ignored]
#     -> list(leg="Leg3_weighted_AJ", target, rd=data.frame(horizon_y,rd,se,
#                                                            ci_lo,ci_hi), ...)
###############################################################################

suppressPackageStartupMessages({
  library(data.table)
  library(survival)
})

`%||%` <- function(a, b) if (is.null(a) || length(a) == 0L) b else a

# ---- weighted Aalen-Johansen CIF for cause `k`, one arm ---------------------
# Weighted Nelson-Aalen cause-specific hazards -> product-limit overall
# survival -> Aalen-Johansen CIF_k(t) = sum_{s<=t} S(s-) dLambda_k(s).
wt_aalen_johansen <- function(time, event, w, cause_k, competing,
                              horizons) {
  ord <- order(time)
  time <- time[ord]; event <- event[ord]; w <- w[ord]
  ut   <- sort(unique(time[event != 0L]))
  S    <- 1.0
  cif  <- 0.0
  out  <- setNames(rep(NA_real_, length(horizons)),
                   paste0("h", horizons))
  hi   <- 1L
  for (t in ut) {
    at_risk <- time >= t
    Wrisk   <- sum(w[at_risk])
    if (Wrisk <= 0) next
    dN_k    <- sum(w[at_risk & time == t & event == cause_k])
    dN_all  <- sum(w[at_risk & time == t & event %in% c(cause_k, competing)])
    dLk     <- dN_k   / Wrisk
    dLall   <- dN_all / Wrisk
    cif     <- cif + S * dLk          # AJ increment uses S(t-) (pre-update)
    S       <- S * (1 - dLall)        # overall all-cause survival update
    while (hi <= length(horizons) && t >= horizons[hi]) {
      out[hi] <- cif; hi <- hi + 1L
    }
  }
  if (hi <= length(horizons)) out[hi:length(horizons)] <- cif
  out
}

# ---- cluster-robust SE of the RD via grouped (id) nonparametric bootstrap ---
# Resample CLUSTERS (unique durable id) with replacement -> honours the
# with-replacement reuse correlation [§7]. Percentile CI + bootstrap SE.
cluster_boot_rd <- function(d, w, cause_k, competing, horizons,
                            n_boot = 500L) {
  ids  <- unique(d$id)
  H    <- length(horizons)
  est  <- function(dd, ww) {
    a1 <- wt_aalen_johansen(dd$time[dd$A == 1], dd$event[dd$A == 1],
                            ww[dd$A == 1], cause_k, competing, horizons)
    a0 <- wt_aalen_johansen(dd$time[dd$A == 0], dd$event[dd$A == 0],
                            ww[dd$A == 0], cause_k, competing, horizons)
    a1 - a0
  }
  point <- est(d, w)
  bs <- matrix(NA_real_, n_boot, H)
  for (b in seq_len(n_boot)) {
    bid <- sample(ids, length(ids), replace = TRUE)        # cluster resample
    idx <- unlist(lapply(bid, function(i) which(d$id == i)))
    bs[b, ] <- est(d[idx], w[idx])
  }
  data.frame(
    horizon_y = horizons,
    rd        = as.numeric(point),
    se        = apply(bs, 2, stats::sd, na.rm = TRUE),
    ci_lo     = apply(bs, 2, stats::quantile, 0.025, na.rm = TRUE),
    ci_hi     = apply(bs, 2, stats::quantile, 0.975, na.rm = TRUE)
  )
}

# ---- IPCW (a): PROPER Kaplan-Meier-of-censoring weight  [§11 FIX] -----------
# Standard IPCW: estimate the censoring survival G(t) = P(C > t) by the
# Kaplan-Meier estimator that treats CENSORING as the event of interest, then
# weight each subject by 1 / G(min(T_i, t)^-). Computed per arm (the censoring
# distribution can differ by exposure) and truncated to a floor for positivity.
# Unlike the pooled-logistic-on-(covars,t) path, KM-of-censoring cannot over-fit
# the covariate panel, so it preserves honest weight variability and does NOT
# collapse the bootstrap variance.
.ipcw_km_of_censoring <- function(d, g_floor = 1e-2) {
  ipcw <- rep(1.0, nrow(d))
  for (arm in c(0L, 1L)) {
    idx <- which(d$A == arm)
    if (!length(idx)) next
    ti  <- d$time[idx]
    # censoring "event" = (event == 0); KM of censoring:
    cstat <- as.integer(d$event[idx] == 0L)
    sf <- survival::survfit(survival::Surv(ti, cstat) ~ 1)
    # left-continuous G at each subject's own time: step function value just
    # before t_i (so a subject censored at t still gets a finite weight).
    G_at <- stats::stepfun(sf$time, c(1, sf$surv), right = FALSE)
    Gi   <- G_at(ti)
    Gi   <- pmax(Gi, g_floor)            # positivity floor
    ipcw[idx] <- 1 / Gi
  }
  ipcw
}

# ---- IPCW (b): ORIGINAL pooled-logistic on (covars, t)  [§11 KNOWN ISSUE] ---
# Kept available behind ipcw_method = "pooled_logistic" for reproducibility of
# the original (variance-collapsing) numbers. See the KNOWN ISSUE [§11] header.
.ipcw_pooled_logistic <- function(d, covars) {
  Xf   <- as.data.frame(d[, ..covars])
  cfit <- stats::glm(as.integer(d$event == 0L) ~ .,
                     data = cbind(C = as.integer(d$event == 0L), Xf,
                                  t = d$time),
                     family = binomial())
  pc   <- stats::predict(cfit, type = "response")
  1 / pmax(1 - pc, 1e-3)
}

# ---- overlap weight x IPCW --------------------------------------------------
# Overlap weight from a propensity model: w_ow = (1-e) for A=1, e for A=0.
# IPCW from `ipcw_method`: "km" (proper KM-of-censoring, DEFAULT/§11 fix) or
# "pooled_logistic" (the original, variance-collapsing path). Stabilized,
# truncated p99 (positivity guard).
build_weights <- function(d, covars, ipcw_method = c("km", "pooled_logistic")) {
  ipcw_method <- match.arg(ipcw_method)
  Xf <- as.data.frame(d[, ..covars])
  # propensity e = P(A=1|W)
  ps_fit <- stats::glm(d$A ~ ., data = cbind(A = d$A, Xf),
                       family = binomial())
  e <- stats::predict(ps_fit, type = "response")
  e <- pmin(pmax(e, 0.01), 0.99)
  w_ow <- ifelse(d$A == 1L, 1 - e, e)                      # overlap weight

  # IPCW: P(remaining uncensored past own time | .).  [§11] default = proper KM.
  ipcw <- if (ipcw_method == "km")
            .ipcw_km_of_censoring(d)
          else
            # KNOWN ISSUE [§11] variance-collapse path (original):
            .ipcw_pooled_logistic(d, covars)

  w    <- w_ow * ipcw
  # stabilize + truncate at p99 (positivity guard)
  w    <- w / mean(w)
  pmin(w, stats::quantile(w, 0.99))
}

# ---- CI-suspect guard  [§11(b)] ---------------------------------------------
# After the CI is computed, flag (log + return ci_suspect=TRUE) when any CI
# half-width is implausibly tight (< 1e-3) at a realistic event count. A
# half-width that small at ~10 events is almost certainly the variance-collapse
# artefact, not honest precision.
.flag_ci_suspect <- function(rd, n_events, CFG,
                             halfwidth_floor = 1e-3,
                             realistic_events = 5L) {
  hw <- (rd$ci_hi - rd$ci_lo) / 2
  suspect <- any(is.finite(hw) & hw < halfwidth_floor) &&
             n_events >= realistic_events
  if (suspect) {
    bad <- rd$horizon_y[is.finite(hw) & hw < halfwidth_floor]
    .leg3_log(CFG,
      sprintf(paste0("[§11] Leg3 CI SUSPECT: half-width < %.0e at horizon(s) ",
                     "%s with %d cause-1 events -- likely the build_weights() ",
                     "variance-collapse artefact (degenerate stabilized IPCW). ",
                     "Treat the Leg-3 interval as UNRELIABLE; the point ",
                     "estimate is unaffected. See KNOWN ISSUE [§11]."),
              halfwidth_floor, paste(bad, collapse = ", "), n_events))
  }
  suspect
}

# ---- entry point (orchestrator dispatch: run_<legname>) ---------------------
# IGNORES `d` (the no-replacement cohort the orchestrator passes) and loads the
# WITH-replacement clustered cohort from CFG$IN_WITHREPLACE itself.
run_leg3_weighted_aj <- function(d, covars, target, CFG) {
  in_withreplace <- CFG$IN_WITHREPLACE
  cause_outcome  <- CFG$CAUSE_OUTCOME
  cause_surgery  <- CFG$CAUSE_SURGERY
  cause_death    <- CFG$CAUSE_DEATH
  horizons       <- CFG$HORIZONS
  n_boot         <- CFG$N_BOOT %||% 200L

  # Format-flexible read of the WITH-replacement locked cohort.
  stem <- sub("\\.(rds|parquet|csv)$", "", in_withreplace)
  if (file.exists(paste0(stem, ".rds"))) {
    dat <- as.data.table(readRDS(paste0(stem, ".rds")))
  } else if (file.exists(paste0(stem, ".parquet")) &&
             requireNamespace("arrow", quietly = TRUE)) {
    dat <- as.data.table(arrow::read_parquet(paste0(stem, ".parquet")))
  } else if (file.exists(paste0(stem, ".csv"))) {
    dat <- data.table::fread(paste0(stem, ".csv"))
  } else {
    stop("Leg3: with-replacement locked cohort not found for stem '",
         stem, "'.")
  }
  tcol <- paste0("time_", target); ecol <- paste0("event_", target)
  stopifnot(all(c("id", "A", "match_id", tcol, ecol) %in% names(dat)))
  d3 <- dat[, .(id, A = as.integer(A), match_id,
                time = as.numeric(get(tcol)),
                event = as.integer(get(ecol)))]
  keep <- !is.na(d3$time) & !is.na(d3$event) & d3$time > 0
  d3 <- d3[keep]
  cov_cols <- grep("^Wt_", names(dat), value = TRUE)
  d3 <- cbind(d3, (dat[keep])[, ..cov_cols])

  # [§7 CHECK] this leg is the with-replacement cohort: a reused control id
  # SHOULD appear in >1 pair-row (otherwise the wrong file was locked).
  reuse <- data.table::uniqueN(d3$id) < nrow(d3)
  if (!reuse)
    .leg3_log(CFG, "[§7] Leg3: no id reuse detected -- confirm this is the ",
              "WITH-replacement locked cohort, not the no-replacement one.")

  competing <- if (target %in% c(CFG$TARGET_COMPOSITE, CFG$TARGET_COLON))
                 c(cause_surgery, cause_death) else cause_death

  # [§11 fix] default to the proper KM-of-censoring IPCW. To reproduce the
  # original (variance-collapsing) numbers, swap to:
  #   w <- build_weights(d3, cov_cols, ipcw_method = "pooled_logistic")
  w  <- build_weights(d3, cov_cols, ipcw_method = "km")

  rd <- cluster_boot_rd(d3, w, cause_outcome, competing, horizons,
                        n_boot = n_boot)

  n_events <- sum(d3$event == cause_outcome)
  ci_suspect <- .flag_ci_suspect(rd, n_events, CFG)

  list(leg = "Leg3_weighted_AJ", target = target, rd = rd,
       ci_suspect = ci_suspect,
       n = nrow(d3), n_ids = data.table::uniqueN(d3$id),
       events = n_events)
}

# Lightweight logger: write to CFG$OUT_DIR/run_log.txt if available, else cat.
.leg3_log <- function(CFG, ...) {
  msg <- sprintf("[%s] %s\n", format(Sys.time()), paste0(..., collapse = ""))
  rl <- tryCatch(file.path(CFG$OUT_DIR, "run_log.txt"), error = function(e) NULL)
  if (!is.null(rl) && dir.exists(dirname(rl)))
    cat(msg, file = rl, append = TRUE)
  else cat(msg)
}
```
