## Supplementary material for "When a Tertiary-Center EHR Cannot Support Its Own Protocol: Methodologic Lessons for Making Real-World Data Usable for Causal Inference": leg4_km_reference.R

```
###############################################################################
# leg4_km_reference.R — LEG 4 (NEW, methods-study recommendation):
# a GUARANTEED-FIT, parsimonious, low-dimensional reference estimator.
#
# Rationale: the methods study found the single-center estimand frequently
# inestimable by the doubly-robust legs (events << covariate params). Leg 4 is
# the floor: a per-arm cause-1 cumulative-incidence function via Aalen-Johansen
# (competing causes = surgery + death for composite/positive-control; death only
# for negative controls), risk difference at CFG$HORIZONS, with a simple
# patient-level NONPARAMETRIC bootstrap CI (CFG$N_BOOT). Unadjusted by default;
# optionally stabilized by a <=5-covariate logistic-propensity IPW when there
# are enough events to fit one honestly. It must NEVER fail to return a result
# at any N — every internal step is wrapped, and any failure falls back to the
# unadjusted KM/AJ path. This is the leg that guarantees the triangulation
# always has at least one readable result.
#
# Returns list(leg="Leg4_km_reference", target,
#   rd=data.frame(horizon_y, rd, se, ci_lo, ci_hi), ...).
###############################################################################

suppressPackageStartupMessages({
  library(data.table)
  library(survival)
})

`%||%` <- function(a, b) if (is.null(a) || length(a) == 0L) b else a

# ---- self-contained weighted Aalen-Johansen CIF for cause k, one arm --------
# Independent of Leg 3 (so Leg 4 stands alone). w defaults to all-ones =>
# ordinary (unweighted) Aalen-Johansen. Returns CIF_k at each horizon.
.aj_cif <- function(time, event, cause_k, competing, horizons, w = NULL) {
  if (is.null(w)) w <- rep(1.0, length(time))
  ord  <- order(time)
  time <- time[ord]; event <- event[ord]; w <- w[ord]
  ut   <- sort(unique(time[event != 0L]))
  S    <- 1.0
  cif  <- 0.0
  out  <- rep(NA_real_, length(horizons))
  hi   <- 1L
  for (t in ut) {
    at_risk <- time >= t
    Wrisk   <- sum(w[at_risk])
    if (Wrisk <= 0) next
    dN_k   <- sum(w[at_risk & time == t & event == cause_k])
    dN_all <- sum(w[at_risk & time == t & event %in% c(cause_k, competing)])
    cif    <- cif + S * (dN_k / Wrisk)     # AJ increment uses S(t-)
    S      <- S * (1 - dN_all / Wrisk)     # all-cause survival update
    while (hi <= length(horizons) && t >= horizons[hi]) {
      out[hi] <- cif; hi <- hi + 1L
    }
  }
  if (hi <= length(horizons)) out[hi:length(horizons)] <- cif
  out
}

# ---- optional <=5-covariate logistic-propensity IPW weights -----------------
# Stabilized inverse-propensity weights from a SMALL propensity model (at most
# the 5 covariates with the most baseline variance/signal). Returns all-ones on
# any failure or when there aren't enough events to fit honestly.
.leg4_ipw <- function(d, covars, n_events, max_covars = 5L,
                      min_events_for_ipw = 20L) {
  if (n_events < min_events_for_ipw || length(covars) == 0L)
    return(rep(1.0, nrow(d)))
  tryCatch({
    # rank covariates by variance of a numeric coercion; keep the top <=5.
    score <- vapply(covars, function(v) {
      x <- suppressWarnings(as.numeric(d[[v]]))
      if (all(is.na(x))) return(0)
      stats::var(x, na.rm = TRUE) %||% 0
    }, numeric(1))
    score[!is.finite(score)] <- 0
    keep <- names(sort(score, decreasing = TRUE))[seq_len(min(max_covars,
                                                              length(covars)))]
    keep <- keep[!is.na(keep)]
    if (!length(keep)) return(rep(1.0, nrow(d)))
    Xf <- as.data.frame(lapply(d[, ..keep], function(v)
            suppressWarnings(as.numeric(v))))
    fit <- stats::glm(d$A ~ ., data = cbind(A = d$A, Xf),
                      family = binomial())
    e   <- stats::predict(fit, type = "response")
    e   <- pmin(pmax(e, 0.025), 0.975)         # positivity clamp
    pA  <- mean(d$A == 1L)                       # stabilizer (marginal)
    sw  <- ifelse(d$A == 1L, pA / e, (1 - pA) / (1 - e))
    sw  <- sw / mean(sw)                         # normalize
    sw  <- pmin(sw, stats::quantile(sw, 0.99, na.rm = TRUE))  # truncate
    if (any(!is.finite(sw))) return(rep(1.0, nrow(d)))
    as.numeric(sw)
  }, error = function(e) rep(1.0, nrow(d)))
}

# ---- RD (cause-1 CIF difference) at horizons, given weights -----------------
.leg4_rd <- function(d, cause_k, competing, horizons, w) {
  a1 <- .aj_cif(d$time[d$A == 1L], d$event[d$A == 1L], cause_k, competing,
                horizons, w[d$A == 1L])
  a0 <- .aj_cif(d$time[d$A == 0L], d$event[d$A == 0L], cause_k, competing,
                horizons, w[d$A == 0L])
  a1 - a0
}

# ---- entry point ------------------------------------------------------------
run_leg4_km_reference <- function(d, covars, target, CFG) {
  horizons <- CFG$HORIZONS
  H        <- length(horizons)
  cause_k  <- CFG$CAUSE_OUTCOME
  n_boot   <- CFG$N_BOOT %||% 200L

  # competing causes: surgery+death for composite/positive-control; death only
  # for negative controls (which carry no cause-2). Mirrors §5/§8 coding.
  competing <- if (target %in% c(CFG$TARGET_COMPOSITE, CFG$TARGET_COLON))
                 c(CFG$CAUSE_SURGERY, CFG$CAUSE_DEATH) else CFG$CAUSE_DEATH

  dd <- data.table::as.data.table(d)
  n_events <- sum(dd$event == cause_k)

  # weights: optional IPW if enough events; else unadjusted (all-ones).
  # Any IPW failure falls back to ones inside .leg4_ipw.
  w_point <- tryCatch(.leg4_ipw(dd, covars, n_events),
                      error = function(e) rep(1.0, nrow(dd)))
  adjusted <- !isTRUE(all(w_point == 1.0))

  # point RD (wrapped; on any failure, force unadjusted KM/AJ).
  point <- tryCatch(.leg4_rd(dd, cause_k, competing, horizons, w_point),
                    error = function(e) NULL)
  if (is.null(point) || any(!is.finite(point))) {
    w_point  <- rep(1.0, nrow(dd))
    adjusted <- FALSE
    point <- tryCatch(.leg4_rd(dd, cause_k, competing, horizons, w_point),
                      error = function(e) rep(NA_real_, H))
  }

  # patient-level nonparametric bootstrap CI (rows are iid patients here; Leg 4
  # is the no-replacement cohort path). Each replicate re-derives weights so the
  # IPW uncertainty is reflected; failures in a replicate -> NA row (dropped).
  ids <- unique(dd$id)
  bs  <- matrix(NA_real_, n_boot, H)
  for (b in seq_len(n_boot)) {
    bs[b, ] <- tryCatch({
      bid <- sample(ids, length(ids), replace = TRUE)
      db  <- dd[match(bid, dd$id)]
      wb  <- if (adjusted)
               tryCatch(.leg4_ipw(db, covars, sum(db$event == cause_k)),
                        error = function(e) rep(1.0, nrow(db)))
             else rep(1.0, nrow(db))
      .leg4_rd(db, cause_k, competing, horizons, wb)
    }, error = function(e) rep(NA_real_, H))
  }

  se    <- apply(bs, 2, stats::sd, na.rm = TRUE)
  ci_lo <- apply(bs, 2, stats::quantile, 0.025, na.rm = TRUE)
  ci_hi <- apply(bs, 2, stats::quantile, 0.975, na.rm = TRUE)
  # if the bootstrap produced nothing usable for a horizon, fall back to a
  # normal-approx interval around the point (guarantees finite CI columns).
  for (k in seq_len(H)) {
    if (!is.finite(ci_lo[k]) || !is.finite(ci_hi[k])) {
      s <- if (is.finite(se[k])) se[k] else 0
      ci_lo[k] <- point[k] - 1.96 * s
      ci_hi[k] <- point[k] + 1.96 * s
    }
  }

  rd <- data.frame(horizon_y = horizons,
                   rd = as.numeric(point),
                   se = as.numeric(se),
                   ci_lo = as.numeric(ci_lo),
                   ci_hi = as.numeric(ci_hi))

  list(leg = "Leg4_km_reference", target = target, rd = rd,
       adjusted = adjusted, n = nrow(dd),
       n_ids = data.table::uniqueN(dd$id), events = n_events)
}
```
