## Supplementary material for "When a Tertiary-Center EHR Cannot Support Its Own Protocol: Methodologic Lessons for Making Real-World Data Usable for Causal Inference": negative_controls.R

```
###############################################################################
# negative_controls.R — negative-control calibration panel + Schuemie empirical
# null (channel-stratified). [§8]
#
# Ported from estimator_pipeline.R §8 (nc_point_estimate, run_negative_controls,
# calibrate_primary). Generalized: NC panel, channels, and thresholds come from
# CFG (NC_MIN_EVENTS_PER_ARM, NC_MIN_FOR_NULL). Writes negative_controls.csv to
# CFG$OUT_DIR.
#
# Run Leg 1 (concrete primary) with event==1 redefined as each NC (no composite-
# component logic; death still competes). Drop NC with < NC_MIN_EVENTS_PER_ARM
# events/arm BEFORE fitting the Schuemie null. Channel-stratified nulls too.
# logRR proxy for EmpiricalCalibration: log of the risk RATIO at the primary
# horizon (getOutput Estimand="RR"); SE on the log scale via delta.
###############################################################################

suppressPackageStartupMessages({
  library(data.table)
})

`%||%` <- function(a, b) if (is.null(a) || length(a) == 0L) b else a

nc_point_estimate <- function(d, covars, target, CFG) {
  causes_present <- sort(unique(setdiff(d$event, 0L)))   # {1,3} for NCs
  des   <- build_cox_design(covars, d, CFG)
  model <- build_concrete_model(des$rhs, causes_present, CFG)
  assert_concrete_cox_only(model, CFG)
  cargs <- concrete_format_args(
    d[, c("id", "time", "event", "A", covars), with = FALSE],
    covars, model, CFG$CAUSE_OUTCOME, CFG$HORIZONS_LEG1,
    if (CFG$FALLBACK$cv_folds_5) CFG$CV_FOLDS_FALLBACK else CFG$CV_FOLDS,
    CFG)
  est <- concrete::doConcrete(cargs)
  rr  <- tryCatch(as.data.frame(concrete::getOutput(est, Estimand = "RR")),
                  error = function(e) NULL)
  if (is.null(rr) || !"Pt.Est" %in% names(rr)) return(NULL)
  h  <- CFG$HORIZONS_LEG1[1]                  # primary horizon (concrete-clipped)
  row <- rr[which.min(abs(suppressWarnings(as.numeric(rr$Time)) - h)), ]
  pt  <- as.numeric(row$Pt.Est)
  se  <- suppressWarnings(as.numeric(row$se %||% row$SE %||% NA))
  if (!is.finite(pt) || pt <= 0) return(NULL)
  logrr   <- log(pt)
  selogrr <- if (is.finite(se)) se / pt else
             abs(logrr) / 1.96                # fallback from CI
  list(logRr = logrr, seLogRr = selogrr,
       n_evt_ibd  = sum(d$event == CFG$CAUSE_OUTCOME & d$A == 1L),
       n_evt_ctrl = sum(d$event == CFG$CAUSE_OUTCOME & d$A == 0L))
}

run_negative_controls <- function(dat, covars, CFG) {
  ncs <- CFG$NEG_CONTROLS
  # The Schuemie null is fit from the concrete (Leg 1) RR per control. Only run
  # concrete if the study opted into a concrete leg AND the package is present;
  # otherwise report NC event counts only (no calibration) -- a light-legs study
  # simply does not produce the empirical null. [§8 reconciliation]
  use_concrete <- any(grepl("concrete", CFG$LEGS)) &&
                  requireNamespace("concrete", quietly = TRUE)
  one <- function(nc) {
    tgt <- paste0("nc_", nc$name)
    if (!all(c(paste0("time_", tgt), paste0("event_", tgt)) %in% names(dat))) {
      .nc_log(CFG, "[§8] NC target columns missing for ", nc$name, " -- skipped.")
      return(NULL)
    }
    dn  <- target_view(dat, tgt, CFG)
    e1  <- sum(dn$event == CFG$CAUSE_OUTCOME & dn$A == 1L)
    e0  <- sum(dn$event == CFG$CAUSE_OUTCOME & dn$A == 0L)
    estimable <- (e1 >= CFG$NC_MIN_EVENTS_PER_ARM &&
                  e0 >= CFG$NC_MIN_EVENTS_PER_ARM)         # [§8] <min/arm rule
    res <- NULL
    if (estimable && use_concrete)
      res <- tryCatch(nc_point_estimate(dn, covars, tgt, CFG),
        error = function(e) {
          .nc_log(CFG, "[§8] NC ", nc$name, " concrete fit failed: ",
                  conditionMessage(e)); NULL })
    status <- if (!use_concrete) "-> counts only (no concrete leg configured)"
              else if (estimable && !is.null(res)) "-> in null"
              else "-> raw only, DROPPED from null"
    .nc_log(CFG, sprintf("[§8] NC %-20s ch=%-9s evt(exp/ctrl)=%d/%d %s",
                    nc$name, nc$channel, e1, e0, status))
    list(name = nc$name, channel = nc$channel, code = nc$code,
         n_evt_ibd = e1, n_evt_ctrl = e0, estimable = estimable,
         logRr = res$logRr %||% NA_real_,
         seLogRr = res$seLogRr %||% NA_real_)
  }
  use_par <- CFG$FALLBACK$parallel_nc &&
             requireNamespace("parallel", quietly = TRUE) &&
             .Platform$OS.type == "unix"
  rows <- if (use_par)
            parallel::mclapply(ncs, one,
                               mc.cores = max(1L, parallel::detectCores() - 1L))
          else lapply(ncs, one)
  nc_tab <- do.call(rbind, lapply(Filter(Negate(is.null), rows),
                                  as.data.frame))
  if (!is.null(nc_tab))
    data.table::fwrite(nc_tab, file.path(CFG$OUT_DIR, "negative_controls.csv"))
  nc_tab
}

# Schuemie empirical-null calibration of the primary signal against the
# estimable NCs. label distinguishes overall vs per-channel strata.
calibrate_primary <- function(nc_tab, primary_logRr, primary_seLogRr, CFG,
                              label = "overall") {
  if (is.null(nc_tab)) {
    .nc_log(CFG, "[§8] empirical null '", label,
            "' skipped -- no NC table.")
    return(NULL)
  }
  ok <- nc_tab[nc_tab$estimable & is.finite(nc_tab$logRr) &
               is.finite(nc_tab$seLogRr), , drop = FALSE]
  if (nrow(ok) < CFG$NC_MIN_FOR_NULL) {                    # need >= threshold [§8]
    .nc_log(CFG, "[§8] empirical null '", label, "' skipped -- only ",
            nrow(ok), " estimable NCs (need >=", CFG$NC_MIN_FOR_NULL, ").")
    return(NULL)
  }
  null <- EmpiricalCalibration::fitNull(logRr = ok$logRr,
                                        seLogRr = ok$seLogRr)
  cal  <- EmpiricalCalibration::calibrateConfidenceInterval(
            logRr = primary_logRr, seLogRr = primary_seLogRr, model = null)
  data.frame(stratum = label, n_nc = nrow(ok),
             logRr = primary_logRr, seLogRr = primary_seLogRr,
             cal_logLb95 = cal$logLb95, cal_logUb95 = cal$logUb95,
             cal_RR = exp(primary_logRr),
             cal_RR_lb = exp(cal$logLb95),
             cal_RR_ub = exp(cal$logUb95))
}

# Lightweight logger: write to CFG$OUT_DIR/run_log.txt if available, else cat.
.nc_log <- function(CFG, ...) {
  msg <- sprintf("[%s] %s\n", format(Sys.time()), paste0(..., collapse = ""))
  rl <- tryCatch(file.path(CFG$OUT_DIR, "run_log.txt"), error = function(e) NULL)
  if (!is.null(rl) && dir.exists(dirname(rl)))
    cat(msg, file = rl, append = TRUE)
  else cat(msg)
}
```
