## Supplementary material for "When a Tertiary-Center EHR Cannot Support Its Own Protocol: Methodologic Lessons for Making Real-World Data Usable for Causal Inference": run_estimator.R

```
#!/usr/bin/env Rscript
###############################################################################
# run_estimator.R — entry point for the config-driven, leg-modular estimator.
#
# This is the generalized port of estimator_pipeline.R §11 (main) wired to the
# locked config.R / io.R contracts and the leg-modular dispatch.
#
# CLI:
#   Rscript run_estimator.R --config <path> [--cohort-dir <dir>] [--out <dir>]
#     --config      (required) study YAML (configs/*.yaml)
#     --cohort-dir  (default ".") dir holding the locked cohort .rds/.parquet/.csv
#     --out         (default "estimator_outputs") output dir
#
# Steps [§7,§8,§8b,§8c,§9]:
#   source() all R/*.R; CFG <- load_cfg(...); set.seed(CFG$SEED);
#   load the no-replacement cohort; run the feasibility gate;
#   for the COMPOSITE target run each leg in CFG$LEGS (dispatch
#   leg<name> -> run_leg<name>) inside tryCatch so one leg failing never halts
#   the others -- on failure call classify_failure() and log the mode;
#   run the POSITIVE CONTROL target through all configured legs;
#   if CFG$POSITIVE_CONTROL_FLOOR, evaluate a positive-control status (PASS if
#   >=1 honest leg's PC point estimate has the expected sign = positive RD) and
#   if not PASS mark the primary UNINTERPRETABLE in the log + diagnostics.json;
#   run negative controls + Schuemie calibrate_primary (overall + per channel);
#   write triangulation.csv, positive_control.csv, negative_controls.csv,
#   diagnostics.json, run_log.txt; end with the [§9] reconciliation-gate line.
###############################################################################

`%||%` <- function(a, b) if (is.null(a) || length(a) == 0L) b else a

# ---- locate this script's R/ dir so we can source the leg files -------------
.script_dir <- function() {
  a <- commandArgs(FALSE)
  f <- sub("^--file=", "", a[grep("^--file=", a)])
  if (length(f)) return(normalizePath(dirname(f)))
  # interactive / sourced fallback
  if (requireNamespace("base", quietly = TRUE)) {
    sf <- tryCatch(sys.frame(1)$ofile, error = function(e) NULL)
    if (!is.null(sf)) return(normalizePath(dirname(sf)))
  }
  getwd()
}

# ---- source the package in dependency order ---------------------------------
.source_pkg <- function(rdir) {
  order <- c("config.R", "io.R", "design.R", "concrete_adapter.R",
             "leg1_concrete.R", "leg2_survtmle.R", "leg3_weighted_aj.R",
             "leg4_km_reference.R", "negative_controls.R", "feasibility.R",
             "diagnostics.R", "triangulation.R")
  for (f in order) {
    fp <- file.path(rdir, f)
    if (file.exists(fp)) source(fp)
  }
}

# ---- minimal CLI parser -----------------------------------------------------
.parse_cli <- function(args) {
  get_opt <- function(flag, default = NULL) {
    i <- which(args == flag)
    if (length(i) && i[1] < length(args)) return(args[i[1] + 1L])
    default
  }
  list(config     = get_opt("--config", NULL),
       cohort_dir = get_opt("--cohort-dir", "."),
       out        = get_opt("--out", "estimator_outputs"))
}

# ---- run-log helper (file-backed, created once OUT_DIR exists) ---------------
.mk_logger <- function(out_dir) {
  runlog <- file.path(out_dir, "run_log.txt")
  function(...) {
    msg <- sprintf("[%s] %s\n", format(Sys.time()),
                   paste0(..., collapse = ""))
    cat(msg)
    cat(msg, file = runlog, append = TRUE)
  }
}

# ---- dispatch a leg name to its run_<name> function -------------------------
.dispatch_leg <- function(legname, d, covars, target, CFG) {
  fn_name <- paste0("run_", legname)
  if (!exists(fn_name, mode = "function"))
    stop("no estimator function '", fn_name, "' for leg '", legname,
         "' (check CFG$LEGS spelling).")
  fn <- get(fn_name, mode = "function")
  fn(d, covars, target, CFG)
}

# ---- run all configured legs on one target; collect results + diagnostics ---
# Returns list(results = named list of leg objects (NULL on failure),
#              diags   = list of per-leg diagnostic records).
.run_target_legs <- function(d, covars, target, CFG, log_run) {
  results <- list()
  diags   <- list()
  n_covars <- length(covars)
  n_ids    <- data.table::uniqueN(d$id)
  n_events <- sum(d$event == CFG$CAUSE_OUTCOME)
  for (legname in CFG$LEGS) {
    res <- tryCatch(
      .dispatch_leg(legname, d, covars, target, CFG),
      error = function(e) {
        msg  <- conditionMessage(e)
        diag <- classify_failure(msg, n_events = n_events,
                                 n_covars = n_covars, n_ids = n_ids)
        log_run(sprintf("[§7] %s %s FAILED: %s | mode=%s :: %s",
                        legname, target, msg, diag$mode, diag$remedy))
        diags[[legname]] <<- list(leg = legname, target = target,
                                  status = "failed", error = msg,
                                  mode = diag$mode,
                                  explanation = diag$explanation,
                                  remedy = diag$remedy,
                                  n_events = n_events, n_covars = n_covars,
                                  n_ids = n_ids)
        NULL })
    if (!is.null(res)) {
      results[[legname]] <- res
      # success diagnostic record (+ power note from the normalized CI)
      f <- tryCatch(fmt_leg(res), error = function(e) NULL)
      pn <- NULL
      if (isTRUE(res$ci_suspect)) {
        # CI flagged unreliable (e.g. Leg 3 variance collapse) -> a power note
        # computed from that half-width would be meaningless; say so instead.
        pn <- list(note = paste0("power note suppressed -- CI flagged ",
                                 "unreliable (ci_suspect); see KNOWN ISSUE [§11]."))
      } else if (!is.null(f) && nrow(f)) {
        hw <- (f$ci_hi[1] - f$ci_lo[1]) / 2
        ev <- res$events %||% n_events
        pn <- tryCatch(power_note(ev, hw), error = function(e) NULL)
      }
      diags[[legname]] <- list(leg = legname, target = target,
                               status = "ok",
                               events = res$events %||% n_events,
                               n_ids = res$n_ids %||% n_ids,
                               ci_suspect = res$ci_suspect %||% FALSE,
                               adjusted = res$adjusted %||% NA,
                               power_note = pn$note %||% NA)
    }
  }
  list(results = results, diags = diags)
}

# ---- positive-control floor [§8c] -------------------------------------------
# PASS if >=1 honest leg's PC point estimate has the EXPECTED SIGN (default
# expected = positive RD, exposure increases risk) at any horizon. A leg is
# "honest" if it produced a finite RD. FAIL if all finite legs have the wrong
# sign; INCONCLUSIVE if no leg produced a finite PC RD.
evaluate_pc_floor <- function(pc_results, CFG, expected_sign = +1L) {
  finite_legs <- character(0)
  pass_legs   <- character(0)
  for (nm in names(pc_results)) {
    f <- tryCatch(fmt_leg(pc_results[[nm]]), error = function(e) NULL)
    if (is.null(f) || !nrow(f)) next
    rd <- suppressWarnings(as.numeric(f$rd))
    rd <- rd[is.finite(rd)]
    if (!length(rd)) next
    finite_legs <- c(finite_legs, nm)
    if (any(sign(rd) == sign(expected_sign) & rd != 0))
      pass_legs <- c(pass_legs, nm)
  }
  status <- if (!length(finite_legs)) "INCONCLUSIVE"
            else if (length(pass_legs)) "PASS" else "FAIL"
  detail <- sprintf(paste0("expected sign = %s RD; finite PC legs = {%s}; ",
                           "sign-correct legs = {%s}."),
                    if (expected_sign >= 0) "positive" else "negative",
                    paste(finite_legs, collapse = ", "),
                    paste(pass_legs, collapse = ", "))
  list(status = status, detail = detail,
       finite_legs = finite_legs, pass_legs = pass_legs,
       expected_sign = if (expected_sign >= 0) "positive" else "negative")
}

# ---- primary RR (concrete) for Schuemie calibration -------------------------
# Returns list(logRr, seLogRr) at the primary horizon, or NULL if concrete is
# unavailable / fails. Mirrors estimator_pipeline.R §11.
.primary_rr_for_calibration <- function(d_comp, covars, CFG, cv, log_run) {
  # The calibration RR is concrete-based; only run it if a concrete leg was
  # opted into. A light-legs study skips Schuemie calibration entirely (and
  # avoids invoking concrete merely because the package happens to be installed).
  if (!any(grepl("concrete", CFG$LEGS))) {
    log_run("[§8] Schuemie calibration skipped -- no concrete leg configured.")
    return(NULL)
  }
  if (!requireNamespace("concrete", quietly = TRUE)) return(NULL)
  rr <- tryCatch({
    cm <- build_concrete_model(build_cox_design(covars, d_comp, CFG)$rhs,
                               sort(unique(setdiff(d_comp$event, 0L))), CFG)
    ca <- concrete_format_args(
            d_comp[, c("id", "time", "event", "A", covars), with = FALSE],
            covars, cm, CFG$CAUSE_OUTCOME, CFG$HORIZONS_LEG1, cv, CFG)
    eo <- concrete::doConcrete(ca)
    as.data.frame(concrete::getOutput(eo, Estimand = "RR"))
  }, error = function(e) {
    log_run("[§8] primary RR for calibration failed: ", conditionMessage(e))
    NULL })
  if (is.null(rr) || !"Pt.Est" %in% names(rr)) return(NULL)
  h  <- CFG$HORIZONS_LEG1[1]
  rw <- rr[which.min(abs(suppressWarnings(as.numeric(rr$Time)) - h)), ]
  pl <- log(as.numeric(rw$Pt.Est))
  ps <- suppressWarnings(as.numeric(rw$se %||% rw$SE %||% NA))
  ps <- if (is.finite(ps)) ps / as.numeric(rw$Pt.Est) else abs(pl) / 1.96
  if (!is.finite(pl)) return(NULL)
  list(logRr = pl, seLogRr = ps)
}

# =============================================================================
# MAIN
# =============================================================================
main <- function() {
  rdir <- .script_dir()
  .source_pkg(rdir)
  suppressPackageStartupMessages(library(data.table))

  opt <- .parse_cli(commandArgs(TRUE))
  if (is.null(opt$config))
    stop("--config <path> is required. Usage: Rscript run_estimator.R ",
         "--config configs/<study>.yaml [--cohort-dir <dir>] [--out <dir>]")

  CFG <- load_cfg(opt$config, cohort_dir = opt$cohort_dir, out_dir = opt$out)
  if (!dir.exists(CFG$OUT_DIR)) dir.create(CFG$OUT_DIR, recursive = TRUE,
                                           showWarnings = FALSE)
  set.seed(CFG$SEED)
  log_run <- .mk_logger(CFG$OUT_DIR)
  log_run(sprintf("==== run_estimator start (study=%s) ====",
                  CFG$STUDY_ID %||% "study"))
  log_run(sprintf("legs requested: %s", paste(CFG$LEGS, collapse = ", ")))

  # ---- load the no-replacement cohort (Legs 1/2/4) ----
  C <- load_cohort(CFG$IN_NOREPLACE, CFG, replacement = FALSE)
  dat <- C$dat; covars <- C$covars
  log_run(sprintf("loaded no-replace cohort: %d rows, %d ids, %d covars; ",
                   nrow(dat), data.table::uniqueN(dat$id), length(covars)),
          sprintf("arms exp=%d ctrl=%d.", sum(dat$A == 1), sum(dat$A == 0)))

  # ---- [§8b] feasibility gate FIRST; honor fallback 1 if slow ----
  fg <- tryCatch(feasibility_gate(dat, covars, CFG),
                 error = function(e) {
                   log_run("[§8b] feasibility gate error: ",
                           conditionMessage(e))
                   list(ok = FALSE, extrap_full_min = NA_real_) })
  if (isTRUE(fg$extrap_full_min > CFG$FEASIBILITY_MAX_MINUTES) &&
      !CFG$FALLBACK$cv_folds_5) {
    CFG$FALLBACK$cv_folds_5 <- TRUE
    log_run(sprintf("[§8b] fallback 1 ENGAGED: CV folds %d -> %d (extrap %.0f ",
                    CFG$CV_FOLDS, CFG$CV_FOLDS_FALLBACK, fg$extrap_full_min),
            sprintf("min > %.0f min cap).", CFG$FEASIBILITY_MAX_MINUTES))
  }
  cv <- if (CFG$FALLBACK$cv_folds_5) CFG$CV_FOLDS_FALLBACK else CFG$CV_FOLDS

  # ---- COMPOSITE PRIMARY: every configured leg ----
  d_comp <- target_view(dat, CFG$TARGET_COMPOSITE, CFG)
  # [§5 CHECK] the positive control is a SEPARATE target, never folded into the
  # composite -- distinct (time_/event_) column pairs.
  pc_ecol <- paste0("event_", CFG$TARGET_COLON)
  if (pc_ecol %in% names(dat))
    stopifnot(!identical(dat[[pc_ecol]], dat[["event_composite"]]))

  comp <- .run_target_legs(d_comp, covars, CFG$TARGET_COMPOSITE, CFG, log_run)
  comp_results <- comp$results
  all_diags    <- comp$diags

  # ---- POSITIVE CONTROL: full pipeline, all configured legs [§5] ----
  pc_status <- NULL
  pc_results <- list()
  if (paste0("time_", CFG$TARGET_COLON) %in% names(dat)) {
    d_pc <- target_view(dat, CFG$TARGET_COLON, CFG)
    pc   <- .run_target_legs(d_pc, covars, CFG$TARGET_COLON, CFG, log_run)
    pc_results <- pc$results
    # tag PC diagnostics distinctly and append
    for (nm in names(pc$diags)) {
      rec <- pc$diags[[nm]]; rec$leg <- paste0(nm, "[PC]")
      all_diags[[paste0(nm, "_pc")]] <- rec
    }
    pc_tri <- do.call(rbind, Filter(Negate(is.null),
                      lapply(pc_results, fmt_leg)))
    if (!is.null(pc_tri) && nrow(pc_tri)) {
      data.table::fwrite(pc_tri, file.path(CFG$OUT_DIR, "positive_control.csv"))
      log_run(sprintf("[§5] positive control (%s): %d leg-rows written.",
                      CFG$TARGET_COLON, nrow(pc_tri)))
    } else {
      log_run(sprintf("[§5] positive control (%s): all legs unavailable.",
                      CFG$TARGET_COLON))
    }

    # ---- [§8c] positive-control floor ----
    if (isTRUE(CFG$POSITIVE_CONTROL_FLOOR)) {
      pc_status <- evaluate_pc_floor(pc_results, CFG, expected_sign = +1L)
      log_run(sprintf("[§8c] positive-control floor: %s -- %s",
                      pc_status$status, pc_status$detail))
      if (!identical(pc_status$status, "PASS")) {
        log_run("[§8c] *** PRIMARY MARKED UNINTERPRETABLE *** the positive ",
                "control was not recovered with the expected (positive) sign; ",
                "report the failure-mode taxonomy, not the primary estimate.")
      }
    }
  } else {
    log_run(sprintf("[§5] positive-control target columns (time_%s) absent ",
                    CFG$TARGET_COLON), "-- floor not evaluated.")
  }

  # ---- [§8] negative-control panel + Schuemie calibration ----
  nc_tab    <- tryCatch(run_negative_controls(dat, covars, CFG),
                        error = function(e) {
                          log_run("[§8] negative-control panel failed: ",
                                  conditionMessage(e)); NULL })
  calib_all <- NULL
  prr <- .primary_rr_for_calibration(d_comp, covars, CFG, cv, log_run)
  if (!is.null(prr) && !is.null(nc_tab)) {
    calib_all <- calibrate_primary(nc_tab, prr$logRr, prr$seLogRr, CFG,
                                   "overall")
    for (ch in unique(nc_tab$channel)) {
      cs <- calibrate_primary(nc_tab[nc_tab$channel == ch, , drop = FALSE],
                              prr$logRr, prr$seLogRr, CFG,
                              paste0("channel_", ch))
      calib_all <- rbind(calib_all, cs)
    }
  }

  # ---- triangulation report (composite legs side by side) ----
  triangulation_report(comp_results, calib_all, CFG, pc_status = pc_status)

  # ---- diagnostics.json (+ UNINTERPRETABLE flag, power notes) ----
  notes <- list()
  if (!is.null(pc_status) && !identical(pc_status$status, "PASS"))
    notes$primary_interpretability <- list(
      verdict = "UNINTERPRETABLE",
      reason = paste0("positive-control floor did not PASS (", pc_status$status,
                      "): ", pc_status$detail))
  else if (!is.null(pc_status))
    notes$primary_interpretability <- list(verdict = "INTERPRETABLE",
      reason = pc_status$detail)
  notes$cv_folds_used <- cv
  notes$feasibility   <- list(timed_leg = fg$timed_leg %||% NA,
                              subsample_secs = fg$subsample_secs %||% NA,
                              extrap_full_min = fg$extrap_full_min %||% NA)
  pc_doc <- if (is.null(pc_status)) list(status = "not_evaluated") else
            list(status = pc_status$status, detail = pc_status$detail,
                 expected_sign = pc_status$expected_sign,
                 sign_correct_legs = pc_status$pass_legs)
  write_diagnostics(file.path(CFG$OUT_DIR, "diagnostics.json"),
                    legs = unname(all_diags), pc_status = pc_doc, notes = notes)
  log_run("[§9] wrote diagnostics.json (per-leg failure modes + remedies).")

  # ---- reconciliation gate [§9]: surface, do not paper over ----
  log_run("[§9] RECONCILIATION GATE: diff this run against the protocol ",
          "(estimand, lag, competing-event coding, NC panel). Any mismatch is ",
          "a bug in code OR protocol -- escalate, do not silently follow one.")
  log_run("==== run_estimator done ====")

  invisible(list(composite = comp_results, positive_control = pc_results,
                 calib = calib_all, pc_status = pc_status,
                 diagnostics = all_diags))
}

if (sys.nframe() == 0L && identical(environment(), globalenv())) {
  if (!interactive()) main()
}
###############################################################################
```
