## Supplementary material for "When a Tertiary-Center EHR Cannot Support Its Own Protocol: Methodologic Lessons for Making Real-World Data Usable for Causal Inference": triangulation.R

```
###############################################################################
# triangulation.R — side-by-side triangulation report [§7,§9]. NO single headline.
#
# Ported from estimator_pipeline.R §10 (fmt_leg, triangulation_report),
# generalized to an arbitrary list of leg results (CFG$LEGS, any order) and to
# an optional positive-control status line.
#
# fmt_leg() normalizes BOTH leg result shapes to (leg, target, horizon_y, rd,
# ci_lo, ci_hi):
#   * the concrete shape: rd has Pt.Est / Time / CI.Lo / CI.Hi columns;
#   * the (horizon_y / rd / ci_lo / ci_hi) shape used by Legs 2/3/4.
###############################################################################

suppressPackageStartupMessages({
  library(data.table)
})

`%||%` <- function(a, b) if (is.null(a) || length(a) == 0L) b else a

fmt_leg <- function(res) {
  if (is.null(res)) return(NULL)
  if (!is.null(res$rd) && "Pt.Est" %in% names(res$rd)) {
    rd <- res$rd
    data.frame(leg = res$leg, target = res$target,
               horizon_y = suppressWarnings(as.numeric(rd$Time)),
               rd = rd$Pt.Est,
               ci_lo = rd[["CI.Lo"]] %||% rd[["lower"]] %||% NA,
               ci_hi = rd[["CI.Hi"]] %||% rd[["upper"]] %||% NA)
  } else if (!is.null(res$rd)) {
    rd <- res$rd
    data.frame(leg = res$leg, target = res$target,
               horizon_y = rd$horizon_y, rd = rd$rd,
               ci_lo = rd$ci_lo, ci_hi = rd$ci_hi)
  } else NULL
}

# legs_list: a (possibly named) list of leg result objects (NULLs tolerated).
# calib: the calibration table (or NULL). pc_status: optional list with at least
# $status (PASS/FAIL/INCONCLUSIVE) and $detail, printed as a status line.
triangulation_report <- function(legs_list, calib, CFG, pc_status = NULL) {
  tri <- do.call(rbind, Filter(Negate(is.null),
                  lapply(legs_list, fmt_leg)))
  if (!is.null(tri))
    data.table::fwrite(tri, file.path(CFG$OUT_DIR, "triangulation.csv"))
  if (!is.null(calib))
    data.table::fwrite(calib,
                       file.path(CFG$OUT_DIR, "calibrated_primary.csv"))

  cat("\n=========== TRIANGULATION (legs side by side) ===========\n")
  if (!is.null(tri)) print(tri, row.names = FALSE) else
    cat("(no leg produced a usable risk-difference table)\n")

  if (!is.null(pc_status)) {
    cat(sprintf("\n----------- POSITIVE-CONTROL FLOOR: %s -----------\n",
                pc_status$status %||% "NOT_EVALUATED"))
    if (!is.null(pc_status$detail)) cat(pc_status$detail, "\n", sep = "")
    if (identical(pc_status$status, "PASS")) {
      cat("Primary estimand is INTERPRETABLE under the positive-control floor.\n")
    } else {
      cat("Primary estimand is **UNINTERPRETABLE**: the positive control was ",
          "not recovered with the expected sign. Report the failure-mode ",
          "taxonomy, not the primary point estimate [§8c].\n", sep = "")
    }
  }

  if (!is.null(calib)) {
    cat("\n----------- empirically-calibrated primary RR -----------\n")
    print(calib, row.names = FALSE)
  }
  cat("\nNOTE: report all legs side by side; concordance across a ",
      "continuous-time DR estimator (Leg1, Cox-flex), an RF-nuisance DR ",
      "estimator (Leg2), a design-based weighted estimator (Leg3), and a ",
      "guaranteed-fit KM reference (Leg4) IS the credibility result for an ",
      "underpowered single-center study [§7].\n", sep = "")
  invisible(tri)
}
```
